# Claims-Based Definitions for Adverse Events After ERCP: A Calibration Study Against a Meta-Analytic Benchmark

**DOI:** 10.64898/2026.12.16.26370643

**Authors:** Mohammad Abuassi, Brendon Wang, Philip R. Chisholm, Nauzer Forbes, Zachary L. Smith

**Author notes:** Corresponding author: Zachary L. Smith, DO, MSc, Division of Gastroenterology and Hepatology, Medical College of Wisconsin 8701 W. Watertown Plank Road, Milwaukee, WI 53226, USA. **Protocol registration:** Open Science Framework, https://doi.org/10.17605/OSF.IO/JV7QY. The protocol was registered before data analysis.

## Abstract

**Background and Aims:** Real-world data are increasingly used to study adverse events (AEs) after endoscopic retrograde cholangiopancreatography (ERCP). The diagnosis codes for several of these AEs are also present when the procedure is performed. We tested whether claims-based definitions can reproduce established AE incidence and measured how much broad definitions overcount.

**Methods:** In this pre-registered study of the TriNetX linked individual patient dataset (IPD), we identified 149,136 ERCP encounters in 91,624 adults (2022-2025). Definitions for the six AEs of the consensus causal attribution framework were calibrated against a meta-analysis of 380 studies, using bidirectional 95% confidence interval (CI) containment. Broad definitions of the kind available in the platform’s cohort-level interface were computed for comparison.

**Results:** Validated IPD definitions met containment for pancreatitis (4.6%; 95% CI 4.5%-4.8%), bleeding (1.5%; 1.5%-1.6%), cholangitis (1.4%; 1.4%-1.5%), and cholecystitis (0.8%; 0.8%-0.9%). Perforation (0.41%) narrowly missed containment, and procedure-attributable mortality could not be estimated. Broad definitions overcounted by 2.3-fold for bleeding to 15.2-fold for cholecystitis, and each exceeded the upper confidence limit of the randomized-trial benchmark. The AE code was already present in the 30 days before ERCP in 3.1% to 12.6% of encounters. Perforation, which is rarely an indication for ERCP, showed little overcount (ratio 1.14).

**Conclusions:** Broad claims-based definitions of post-ERCP AEs overcount events severalfold, largely because the indication for ERCP is recorded again and counted as the outcome. Record-level definitions with explicit temporal and encounter safeguards reproduce benchmark incidence and are released for reuse.

## INTRODUCTION

Endoscopic retrograde cholangiopancreatography (ERCP) is associated with a higher adverse event (AE) burden than most gastrointestinal endoscopic procedures, collectively exceeding 10%^1^. A consensus-based causal attribution framework has standardized the classification of six post-ERCP AEs (pancreatitis, bleeding, cholangitis, cholecystitis, perforation, and procedure-attributable death) ^2^, and a benchmark meta-analysis of over 2 million patients has established pooled incidence estimates for all common AEs ^1^. Together, they provide field-standardized targets against which surrogate endpoint definitions in electronic health record (EHR)-based research can be calibrated.

Real-world data offer a practical way to study these events across many centers and years. Their reliability depends on how each AE is defined. Most post-ERCP AEs have no dedicated diagnosis code, so studies typically count a code such as acute pancreatitis or acute cholangitis recorded within a fixed window after the procedure. For ERCP, this approach has a specific weakness. The diagnoses that define several of its AEs, including pancreatitis, cholangitis, and cholecystitis, are also frequently present at the time of the procedure. The same code can therefore mark the indication before ERCP and the AE after it. This weakness is not specific to any one database but applies to any data source built from diagnosis codes.

The TriNetX Research Network, a global federated real-world data platform aggregating de-identified EHR data from hundreds of millions of patients ^3, 4^, is now widely used in ERCP outcomes research ^5–11^. To date, nearly all ERCP outcomes studies using these data have leveraged the cohort-level data analytics (CLDA) interface, which returns aggregate counts without record-level access. The reported post-ERCP pancreatitis (PEP) rates across these published cohorts range from 2.1% to 18.6%, suggesting that the surrogate definitions used to assess this clinical outcome—which does not have a dedicated diagnosis code that can reliably identify it—are inherently flawed ^9, 11^. The use of a flawed surrogate endpoint in studies that often involve large cohorts of patients risks contaminating evidence syntheses with unreliable pooled estimates.

Whether AE definitions built under the constraints of CLDA can approximate true event rates after ERCP is largely untested, and the available evidence is not reassuring. In studies using internal validation with chart review, 61% to 80% of events coded as acute pancreatitis were in fact true cases ^12, 13^, and fewer than half of post-endoscopic mucosal resection bleeding events identified by a standard CLDA definition on this platform were confirmed as such ^14^. ERCP poses a particular problem, because the diagnosis codes for its AEs, such as cholangitis, are often also the reason the procedure was performed. Distinguishing these requires record-level data. TriNetX also provides a linked individual-level patient dataset (IPD), which allows definitions to be anchored to the timing and setting of each encounter, but no ERCP outcome definitions have been validated in it.

The aim of this pre-registered study was to determine whether surrogate endpoint definitions of ERCP AEs using IPD, which in theory should have both more granularity and manipulability than CLDA, could reproduce the benchmark meta-analysis estimates while remaining within the causal attribution time-relatedness framework. We hypothesized that carefully specified IPD definitions would do so, whereas broad definitions of the kind available through CLDA would not. Secondary aims were to quantify the contribution of each definition design element and to release the validated definitions publicly.

## METHODS

### Data Source and Cohort

All adult patients (age 18 years or older) in the TriNetX Research Network linked dataset with a Current Procedural Terminology (CPT) code for ERCP between 2022 and 2025 were eligible for inclusion. Each ERCP encounter served as an independent unit of analysis, recognizing that some patients underwent more than one procedure during the study period. The final cohort comprised 149,136 ERCP encounters in 91,624 unique adults. Eligibility criteria are detailed in *Supplementary Table S1*. The IPD was downloaded after execution of a data use agreement between TriNetX and the Medical College of Wisconsin on February 3, 2026. The study was reviewed by the Medical College of Wisconsin Institutional Review Board and deemed not human subjects research under 45 CFR 46.102.

### Use of a Large Language Model

Protocol execution was supported by a large language model-based coding agent (Claude Opus 4.7, Anthropic, San Francisco, CA), operated by the lead investigator within the investigator’s institutional computing environment, where the de-identified dataset was stored. The agent generated and executed the analytic code for each candidate definition and returned the results to the investigator. The model received only table schemas and aggregate query results. No dataset records were uploaded for use with the model, and all records remained on the investigator’s institutional workstation. The investigator directed each phase of the analysis, reviewed results as they were generated, and selected the final definitions. Every variant tested, whether proposed by the investigator or the model, was logged, regardless of result.

### Definitions

For each of the six AEs catalogued by the causal attribution framework, candidate IPD definitions were pre-registered specifying five architectural elements: the outcome diagnosis code set, the day-window post-ERCP for ascertainment, the encounter-type filter, the pre-procedural temporal exclusion window, and (where applicable) the requirement for a high-risk pancreaticobiliary intervention at the index encounter. Code lists and encounter-type categorization are reproduced in *Supplementary Tables S2* and *S3*.

Two definitional choices warrant brief description. First, cholecystitis incidence was computed using a denominator restricted to patients with a presumed intact gallbladder. This was operationalized by excluding any patient with a prior cholecystectomy CPT or ICD-10-PCS code or an ICD-10-CM code for acquired absence of the gallbladder (Z90.49). The cholecystitis case definition further required subsequent intervention, defined as cholecystectomy, percutaneous cholecystostomy (CPT 47490), or ICD-10-PCS gallbladder drainage within 30 days of the diagnosis code. Second, cholangitis and cholecystitis ascertainment windows excluded post-ERCP days 0 to 2. This biological-plausibility refinement was motivated by the pathophysiology of these conditions, in which bacterial seeding of the biliary tree and gallbladder bile stasis manifest clinically only beyond the immediate post-procedural period. Codes on days 0 to 2 may equally represent diagnoses that are carried forward from the immediate period prior to ERCP, not new post-procedural events. Both refinements were made after the registered candidate definitions had been evaluated and were not filed as deviations during execution; they are reported as DEVIATION-0005.

### Severity Grading

Cases identified by the validated PEP definition were graded for severity according to the American Society for Gastrointestinal Endoscopy (ASGE) Lexicon ^15^, operationalized in claims. The severity benchmark was taken from a proportional meta-analysis of 128 randomized trials that each reported mild, moderate, and severe PEP separately (mild 65.9%, moderate 27.9%, severe 10.2%)^1^. The severity organ-failure code set was refined after the initial inclusive definition produced an implausibly high severe rate, dominated by sepsis codes that likely represented the indication for urgent ERCP rather than a new procedure-attributable AE. The validated definition is described in the Results.

### Calibration and Counter-Examples

The benchmark was a pre-registered meta-analysis of 380 studies (244 randomized trials and 136 observational studies) identified in seven databases through March 12, 2024, the methodology of which is described in detail elsewhere ^1^. Briefly, eligible studies were full-length English-language reports in which at least 75% of patients underwent ERCP in 2000 or later; observational studies also required at least 500 patients, and studies specifically recruiting high-risk patients were analyzed separately. The consensus definitions formalized in the ASGE Lexicon ^15^ were the reference standard, and incidences were pooled with random-effects models by study design and across designs, separately for all-comers (first-time and repeat ERCP) and first-time ERCP. The protocol named the all-comers estimate pooled across designs as the calibration target for each AE (7,799 to 306,378 patients from 12 to 143 studies per AE; Supplementary Table S4). For cholangitis, the protocol also listed the observational-study estimate (1.5%), which was selected during analysis instead of the pooled estimate (2.5%) because the point estimates diverged most for this AE (4.5% in randomized trials) and the cohort reflects routine care (DEVIATION-0004). The primary calibration criterion, defined a priori, was bidirectional 95% confidence interval (CI) containment: the cohort point estimate had to lie within the benchmark 95% CI, and the benchmark point estimate within the cohort 95% CI. For each AE, a broad counter-example definition was constructed in the CLDA interface by an independent investigator (MA), using the same ERCP cohort definition and index date window (January 1, 2022, through December 31, 2025). Broad definitions applied the outcome code set with no encounter-type restriction, no pre-procedural exclusion, no high-risk intervention requirement, and no denominator refinements, over time windows matching the outer boundary of the causal attribution framework relatedness tiers.

To isolate the contribution of pre-procedural temporal exclusion to AE calibration, the exclusion window was varied across six values (none, 30, 60, 90, 180, and 365 days) while the other components of the validated definition were held constant; for bleeding and cholecystitis, the sweep approximated the validated definitions (Supplementary Section S1.5).

Two further analyses addressed whether the comparison between broad and validated definitions depended on the benchmark. First, the prevalence of each AE diagnosis code in the 30 days before ERCP was measured in the same encounters. Second, in a post hoc analysis, each broad estimate was compared with the upper 95% confidence limit of the randomized-trial benchmark estimate, which was the highest design-specific estimate for every AE (Supplementary Table S4).

### Statistical Analysis

All cohort estimates were per-encounter incidence with Clopper-Pearson exact binomial 95% CIs. The female-to-male relative risk for post-ERCP AEs was computed with a log-binomial standard error. Statistical computation used DuckDB 1.5 for in-database SQL transformations and Python 3.11 with SciPy 1.17. A formal power calculation was not performed because the calibration criterion is a CI containment test against fixed published benchmarks rather than a comparative hypothesis test. All authors had access to the aggregate study data and reviewed and approved the final manuscript.

### Pre-Registration and Transparency

This study was pre-registered on Open Science Framework (https://doi.org/10.17605/OSF.IO/JV7QY), and the protocol was uploaded prior to analysis. Every candidate definition tested and every infeasibility encountered during execution were logged in real time; the complete log is provided in Supplementary Table S5. Three protocol deviations were filed during execution, and two more were identified during manuscript preparation. These and the three infeasibilities are described where relevant in the Results.

## RESULTS

### Cohort

The validation cohort comprised 149,136 ERCP encounters in 91,624 unique adults (51.0% female; mean age 61.0 years, Table 1). Cohort construction and the analytic denominator for each AE are shown in Figure 1. The most common maneuvers were stone removal (CPT 43264 or 43265; 59.4%), stent placement (CPT 43274; 38.0%), and sphincterotomy (CPT 43262; 22.9%).

**Figure 1.**
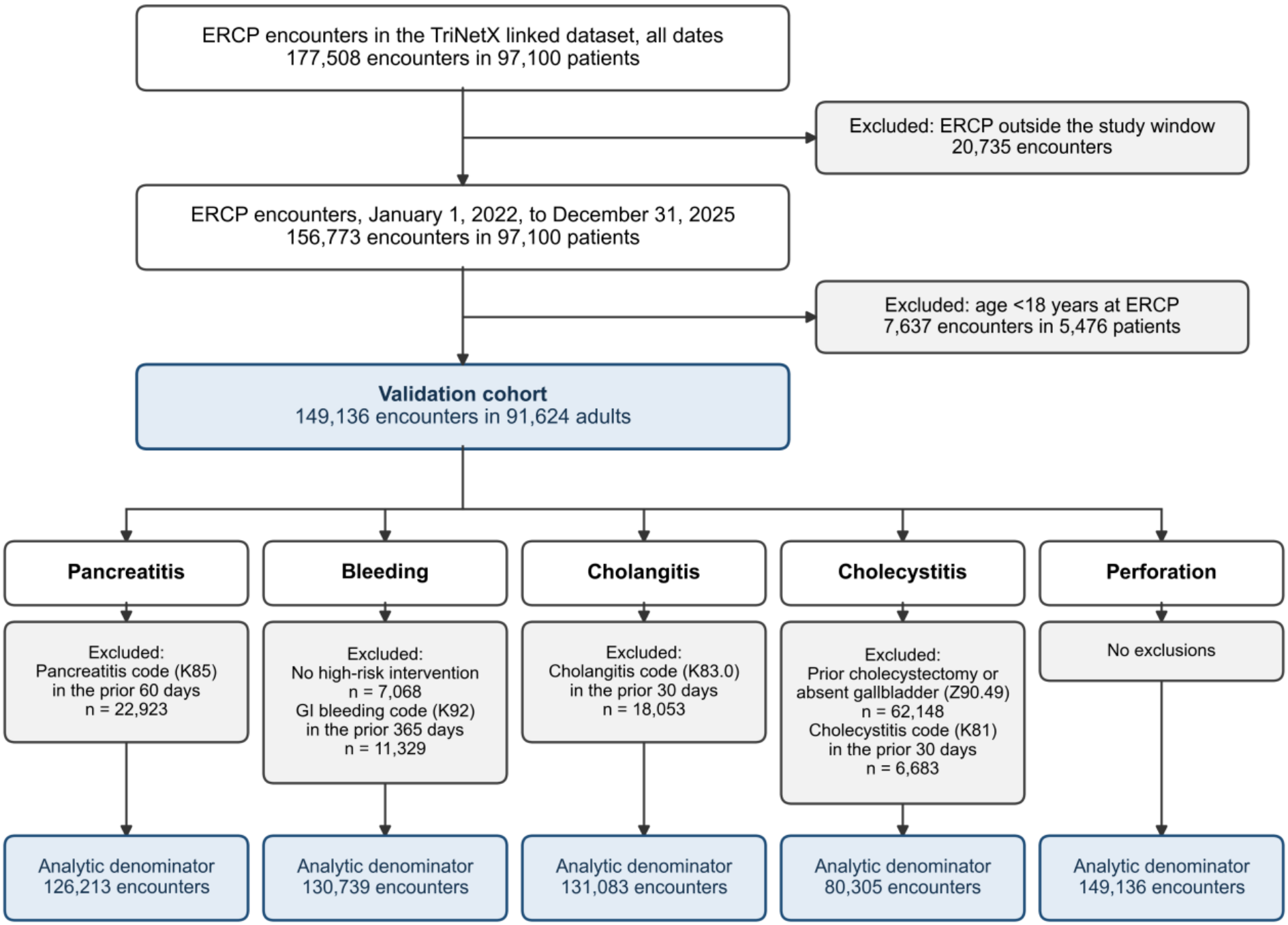
Cohort flow diagram. ERCP encounters in the TriNetX linked individual patient dataset and the analytic denominator of each validated adverse event definition. Within each adverse event, exclusions were applied in the order shown, and each count refers to encounters remaining after the preceding step; perforation required no exclusions. ERCP, endoscopic retrograde cholangiopancreatography; GI, gastrointestinal.

**Table 1.** Validation cohort characteristics: 149,136 ERCP encounters in 91,624 unique adults.

| **Characteristic** | **Value** |
|---|---|
| Total ERCP encounters | 149,136 |
| Unique patients | 91,624 |
| **Demographics** |  |
| Female, n (%) | 76,096 (51.0) |
| Male, n (%) | 72,980 (48.9) |
| Age at ERCP, mean (SD), years | 61.0 (16.7) |
| Age <50 years, n (%) | 35,878 (24.1) |
| **Index procedural characteristics** |  |
| High-risk pancreaticobiliary intervention, n (%)* | 142,068 (95.3) |
| Sphincterotomy (CPT 43262), n (%) | 34,138 (22.9) |
| Biliary stent placement (CPT 43274), n (%) | 56,690 (38.0) |
| Stone removal (CPT 43264/43265), n (%) | 88,652 (59.4) |
| **Indications** |  |
| Choledocholithiasis (K80.3 to K80.8), n (%) | 68,022 (45.6) |
| Malignant biliary/pancreatic obstruction, n (%) | 28,907 (19.4) |
| Pancreatic indication (K86.8x), n (%) | 26,114 (17.5) |
| Sphincter of Oddi dysfunction (K83.4), n (%) | 435 (0.3) |
| **Prior history** |  |
| Prior K85 acute pancreatitis, 365 days, n (%) | 31,893 (21.4) |
| Prior K83.0 cholangitis, 30 days, n (%) | 18,053 (12.1) |

CPT, Current Procedural Terminology; ERCP, endoscopic retrograde cholangiopancreatography; SD, standard deviation.
\* High-risk pancreaticobiliary intervention defined per the consensus causal attribution framework as CPT 43262, 43274 to 43278, 43264, or 43265 at the index ERCP encounter.
Indication and prior-history counts include all encounters. Subgroup denominators in the Results and Supplementary Table S7 are smaller because they include only encounters eligible for the relevant adverse event definition (for example, 363 of the 435 encounters with K83.4 were eligible for the post-ERCP pancreatitis analysis).

### Primary Calibration

Iteratively refined IPD definitions produced estimates within 0.06 absolute percentage points of the corresponding benchmark for four of five AEs (Table 2, Figure 2). The architectural components of each validated definition are listed in Table 3. The validated PEP definition produced estimates of 4.6% (95% CI 4.5%-4.8%) against a benchmark of 4.6%. Bleeding was 1.5% (1.5%-1.6%) against 1.5%, cholangitis 1.4% (1.4%-1.5%) against 1.5% (observational-study estimate; containment was not met against the pooled estimate of 2.5%), and cholecystitis 0.8% (0.8%-0.9%) against 0.8%. All four reached bidirectional 95% CI containment. In the case of perforation, the rate was 0.41% (0.38%-0.45%) against 0.5%. The cohort estimate fell within the benchmark 95% CI, but bidirectional containment was missed by 0.05 percentage points. All candidate definitions tested during execution are listed with their estimates in the complete execution log (Supplementary Table S5).

**Figure 2.**
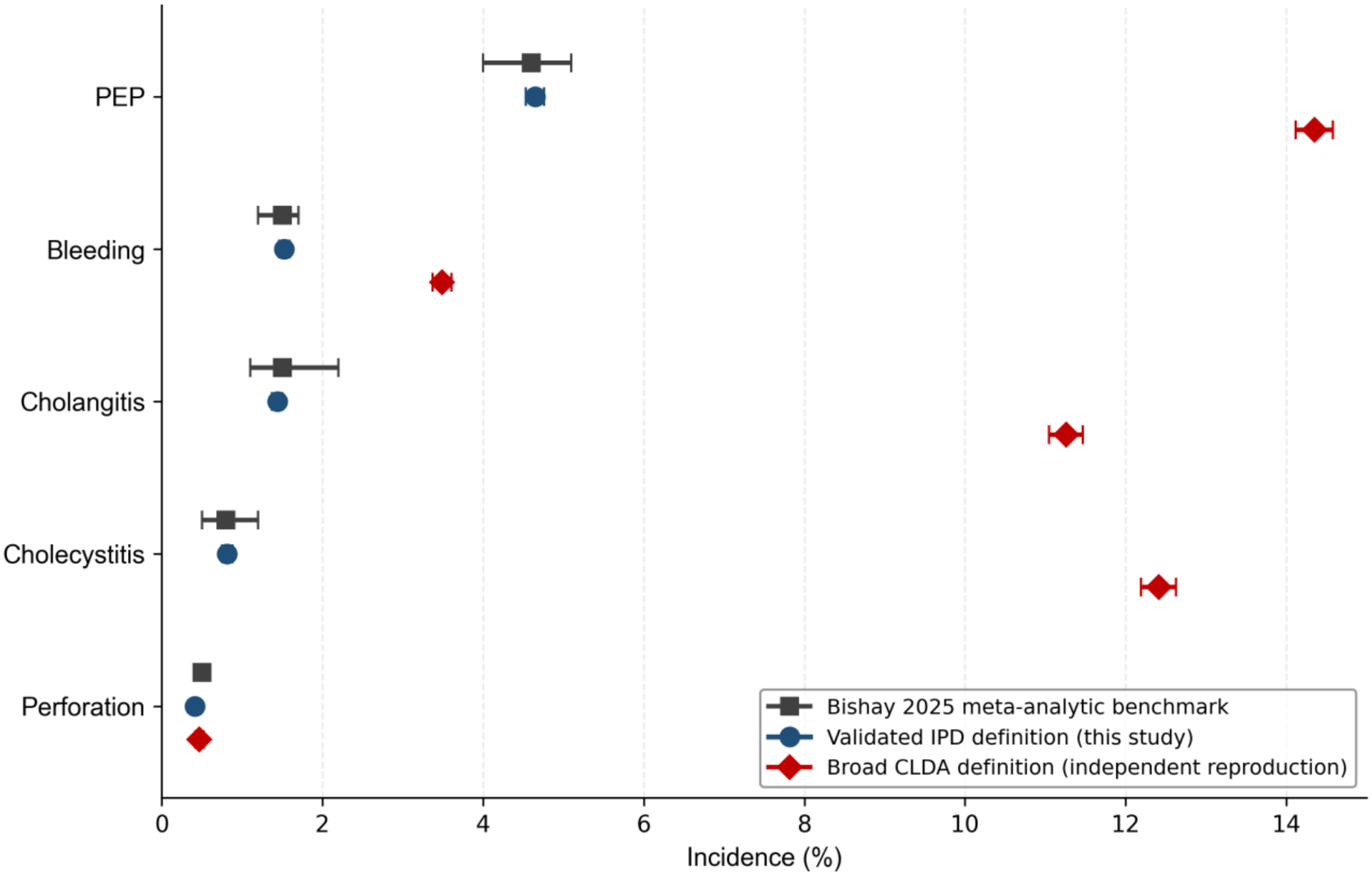
Forest plot of validated individual-patient-data (IPD) claims-based adverse event definition incidence estimates (blue circles), broad cohort-level data analytics (CLDA) counter-example definitions (red diamonds), and benchmark meta-analysis (BMA) estimates (gray squares) across the five estimable post-ERCP adverse events. Horizontal bars indicate 95% confidence intervals (Clopper-Pearson exact binomial for cohort estimates, published CIs for the BMA). Validated estimates are computed in 149,136 ERCP encounters among 91,624 unique adults in the TriNetX linked dataset; broad estimates are from an independent reproduction in the cohort-level data analytics interface over the same index date window (Table 2). Perforation, whose diagnosis codes are not used as indications for ERCP, is the one adverse event for which validated and broad estimates nearly coincide (ratio 1.14). BMA, benchmark meta-analysis; CI, confidence interval; CLDA, cohort-level data analytics; ERCP, endoscopic retrograde cholangiopancreatography; IPD, individual patient data; PEP, post-ERCP pancreatitis.

**Table 2.**
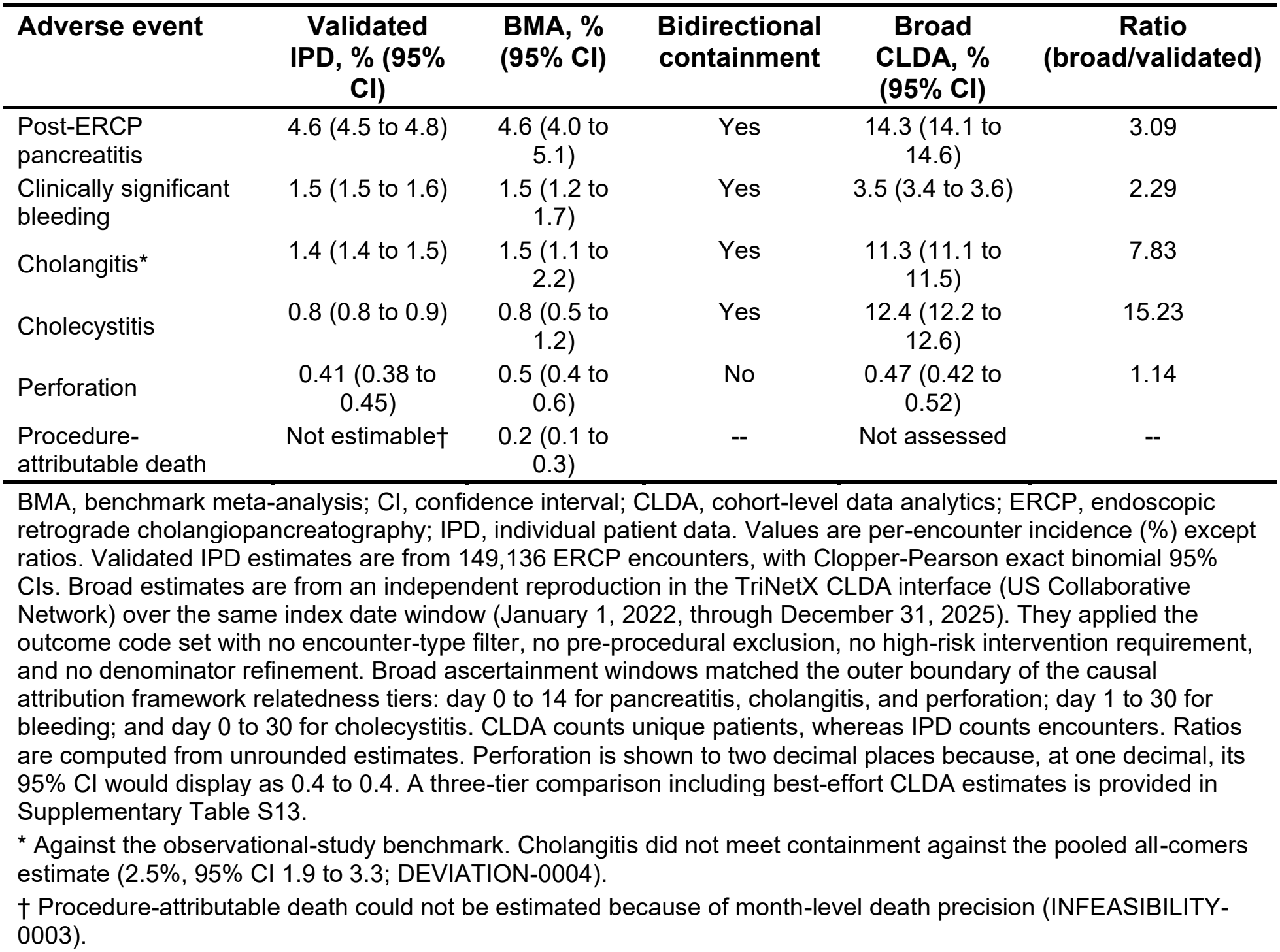
Validated individual patient data (IPD) definitions and broad cohort-level data analytics (CLDA) counter-example definitions compared with the benchmark meta-analysis (BMA).

**Table 3.** Architectural components of validated individual-patient-data claims-based adverse event definitions, calibrated against the benchmark meta-analysis (BMA).

| **Adverse event** | **Outcome codes** | **Ascertainment window** | **Encounter filter** | **Pre-procedural exclusion** | **High-risk intervention required** |
|---|---|---|---|---|---|
| Post-ERCP pancreatitis | K85.x | Day 0 to 2 (any) or day 3 to 7 (IMP/ACUTE/EMER) | Tiered | 60 days | No |
| Bleeding | K92.0, K92.1, K92.2, T81.0, K91.84 | Day 1 to 30 | IMP/ACUTE/EMER/UNKNOWN | 365 days | Yes |
| Cholangitis | K83.0x | Day 3 to 14 | IMP/ACUTE/EMER | 30 days | No |
| Cholecystitis | K81.0, K81.2, K81.9 with confirmation* | Day 3 to 30 | IMP/ACUTE/EMER | 30 days | No (GB-intact denominator) |
| Perforation | K63.1, T81.2, K91.71 | Day 0 to 14 | All | None | No |

ACUTE, acute care; BMA, benchmark meta-analysis; EMER, emergency; GB, gallbladder; IMP, inpatient.
\* Cholecystitis confirmation: subsequent cholecystectomy (CPT or ICD-10-PCS), percutaneous cholecystostomy (CPT 47490), or gallbladder drainage (ICD-10-PCS 0F94) within 30 days of the K81 diagnosis.
The gallbladder-intact denominator for cholecystitis excludes any prior cholecystectomy (CPT or ICD-10-PCS) or ICD-10-CM Z90.49.
High-risk pancreaticobiliary intervention required per the consensus causal attribution framework.

### Mortality

Procedure-attributable mortality could not be estimated in the linked IPD dataset, which records death only at month-level precision (month_year_death field). This precludes day-level attribution to the index ERCP and cause-of-death adjudication. Six variants ranged from 0.9% to 15.5%, none within the benchmark 95% CI. The closest variant, pairing a same-calendar-month death with an AE diagnosis within 30 days after ERCP, produced 0.94%, 4.7-fold above the benchmark. External day-level death linkage would be required for calibration (Supplementary Table S6).

### Broad versus Validated

Broad CLDA counter-example definitions exceeded the validated estimates by 2.3-fold for bleeding to 15.2-fold for cholecystitis (Table 2). Perforation codes (K63.1, T81.2, K91.71) are rarely coded indications for ERCP, and the broad-to-validated ratio was 1.14. Ratios were intermediate for bleeding (2.29) and pancreatitis (3.09) and largest for cholangitis (7.83) and cholecystitis (15.23). The corresponding diagnosis code was already present in the 30 days before ERCP in 3.1% of encounters for bleeding (K92.0–K92.2), 12.6% for pancreatitis (K85), 12.1% for cholangitis (K83.0), and 10.0% for cholecystitis (K81.0, K81.2, K81.9). The absolute excess of broad over validated estimates was 2.0, 9.7, 9.8, and 11.6 percentage points, respectively. Every broad estimate except perforation also exceeded the upper 95% confidence limit of the randomized-trial benchmark, by 1.7-fold for bleeding (3.5% vs 2.1%) and cholangitis (11.3% vs 6.6%), 2.1-fold for pancreatitis (14.3% vs 6.7%), and 6.5-fold for cholecystitis (12.4% vs 1.9%).

### Subgroups

The pre-specified construct-validity criterion, at least two of three subgroup estimates within the benchmark subgroup CIs, was not met for pancreatitis, bleeding, or cholangitis, and an internal risk gradient was assessed instead (DEVIATION-0002). The validated PEP definition produced the risk gradient expected of a definition that correctly discriminates risk. PEP occurred in 14.6% of patients with a sphincter of Oddi dysfunction code (K83.4; n=363), 16.4% of those with pancreatitis 61 to 365 days before ERCP (n=8,970), and 9.8% of those with a pancreatic indication (K86.8; n=18,803), all consistent with published rates in these high-risk strata ^16–20^.

PEP was higher in women than in men (4.9% vs 4.4%; relative risk 1.13, 95% CI 1.08-1.19), although the difference was smaller than the benchmark relative risk of 1.39. Bleeding among patients with biliary or pancreatic malignancy reached 2.4% against a benchmark of 0.7%. This observation is clinically plausible, because 27.6% of these patients also underwent concomitant endoscopic ultrasound with fine-needle aspiration or biopsy. Full subgroup results are in Supplementary Table S7.

### Severity Grading

Severity grading of validated PEP cases reproduced the benchmark mild/moderate/severe distribution (65.9%/27.9%/10.2%) in two of three strata. Mild 65.4% (64.1%-66.6%) and severe 10.5% (9.7%-11.3%) reached bidirectional containment, whereas moderate (24.2%; 23.1%-25.3%) undershot the benchmark by 3.7 percentage points. An initial inclusive organ-failure definition, including any code for sepsis, acute kidney injury, respiratory failure, hepatic failure, shock, or cardiac arrest within 30 days, produced a severe rate of 25.0%, a 2.5-fold overcount. Removing A41 sepsis codes produced the largest single reduction, to 21.1%. Restricting organ failure to shock, acute hepatic failure, or respiratory failure with ventilatory support, occurring within 7 days and absent in the prior 30 days, produced the calibrated rate (Supplementary Table S8; DEVIATION-0003).

### Pre-Procedural Exclusion Sensitivity

Varying the pre-procedural exclusion window across six values showed that no single architectural component drove calibration across all AEs. Pre-procedural exclusion accounted for more than 100% of the gap between a CLDA-style broad definition implemented in the IPD (any code on days 1 to 30, any encounter, no exclusions) and the validated definition for pancreatitis (the other validated components slightly inflate the estimate without it) and 73% for bleeding. For cholangitis and cholecystitis, it accounted for only 15.5% and 13.8%. Exclusion windows beyond 30 to 60 days yielded diminishing returns, with the marginal benefit from 60 to 365 days never exceeding 1 percentage point (Supplementary Table S9). The five protocol deviations and three infeasibilities are summarized in Supplementary Tables S10 and S11.

## DISCUSSION

In this pre-registered study of IPD from 149,136 ERCP encounters, claims-based incidence estimates for four of the five estimable AEs specified by the causal attribution framework ^2^ reproduced point estimates from a benchmark meta-analysis ^1^ to within 0.06 percentage points and met bidirectional confidence interval containment, three against the pooled estimates and cholangitis against the observational-study estimate. The estimated incidence of perforation, while narrowly missing this strict criterion, was still within 0.1 percentage points of the pooled meta-analytic estimate, and procedure-attributable mortality could not be reliably estimated.

Calibrated estimates were achievable only under a specific, reproducible definitional architecture built in IPD. Broad definitions evaluated in the CLDA interface, which nearly all prior TriNetX ERCP studies have used, produced estimates 2.3-fold (bleeding) to 15.2-fold (cholecystitis) higher.

Prior TriNetX ERCP analyses and conference abstracts have reported post-ERCP pancreatitis rates ranging from 1.2% to 18.6%, with rates exceeding 10% in several unexposed comparator arms (Supplementary Table S12). The absolute overcount tracked how often the AE diagnosis code was already present in the 30 days before ERCP, from 2.0 percentage points for bleeding (code present before 3.1% of encounters) to 9.7 to 11.6 points for pancreatitis, cholangitis, and cholecystitis (10.0% to 12.6%). A patient undergoing urgent ERCP for cholangitis carries K83.0 for days afterward, and a definition counting any such code within 30 days records the outcome as post-ERCP cholangitis. Perforation, whose codes are rarely used as ERCP indications, served as a natural negative control, where broad and validated estimates converged to within 14%. We term this indication-as-outcome misclassification (Figure 3), something which cannot be adequately corrected downstream or within CLDA. Cohort-level filters in CLDA cannot substitute, because a Boolean “AND” selects patients with an inpatient encounter somewhere and the code somewhere, without requiring the two to coincide (Supplementary Section S1.9 and Supplementary Table S13). These findings are consistent with prior work showing that code-only definitions overestimate acute pancreatitis ^12, 13^ and that a standard cohort-level TriNetX definition of post-EMR bleeding identified true events in fewer than half of cases^14^.

**Figure 3.**
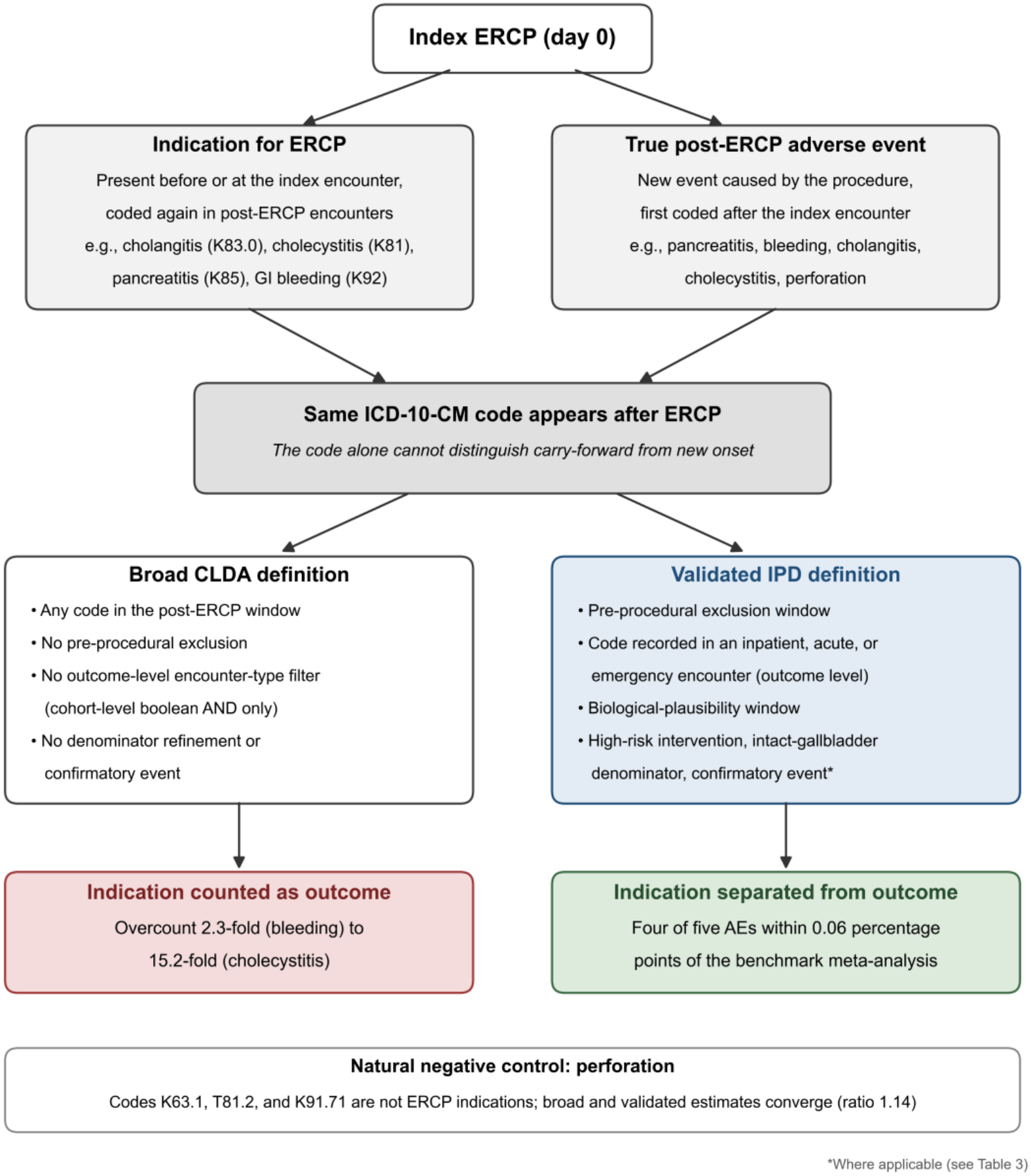
Indication-as-outcome misclassification in claims-based ascertainment of post-ERCP adverse events. A diagnosis code recorded as the indication for ERCP (for example, acute cholangitis, K83.0) is frequently coded again in encounters after the procedure and cannot be distinguished by code alone from a new post-procedural adverse event. Broad definitions implementable through the cohort-level data analytics (CLDA) interface count these carried-forward indication codes as outcomes, overcounting validated estimates by 2.3-fold for bleeding to 15.2-fold for cholecystitis (Table 2). Validated individual patient data (IPD) definitions separate indication from outcome through a pre-procedural exclusion window, an outcome-level encounter-type filter, a biological-plausibility ascertainment window, and, where applicable, a high-risk intervention requirement, an intact-gallbladder denominator, and a confirmatory event (Table 3). Perforation, whose diagnosis codes are not used as ERCP indications, serves as a natural negative control. AE, adverse event; CLDA, cohort-level data analytics; ERCP, endoscopic retrograde cholangiopancreatography; ICD-10-CM, International Classification of Diseases, Tenth Revision, Clinical Modification; IPD, individual patient data.

One may argue that a pooled meta-analytic estimate is an imperfect reference standard. While it does not replace chart review, records cannot be reviewed in a de-identified federated network, and the definitions used in prior ERCP studies in these data have largely gone untested. The benchmark was the most rigorous external reference available. It pooled 380 studies that applied the consensus lexicon definitions, and its randomized trials ascertained AEs prospectively under protocol. Randomized-trial estimates were numerically higher than observational estimates for every AE (Supplementary Table S4). This is consistent with more complete ascertainment, and these estimates are a reasonable upper bound for true incidence. Broad definitions exceeded even the upper confidence limit of that bound for all four AEs whose codes double as indications. More importantly, the overcount was demonstrated within the data themselves. The outcome code was already present in the 30 days before 10.0% to 12.6% of encounters for pancreatitis, cholangitis, and cholecystitis. Removing only the pre-procedural exclusion from the validated pancreatitis definition more than doubled its estimate, from 4.6% to 10.7% (Supplementary Table S9). Perforation, which is rarely an indication, showed little overcount. The validated pancreatitis definition also produced rates in high-risk strata that were never used for calibration, 14.6% after a sphincter of Oddi dysfunction code and 16.4% after recent pancreatitis, both consistent with published rates. In other words, the benchmark set the target for the validated definitions, but it was not needed to show that broad definitions overcount.

When the exposure of interest is associated with the indication for ERCP, as in many comparative analyses, the misclassification becomes differential and the resulting bias has no predictable direction, an outcome-side analogue of confounding by indication ^21^ and protopathic bias ^22^. Even a calibrated definition can blur differences between groups. The validated pancreatitis definition reproduced overall incidence almost exactly, yet the known higher risk in women was smaller than expected (relative risk 1.13, 95% CI 1.08-1.19, versus 1.39 in the benchmark meta-analysis).

These findings are not limited to one platform. TriNetX has well-described limitations. Records cannot be reviewed, death is recorded only to the month, and events treated outside the network are missed. These limitations are the reason that outcome definitions in these data must be validated. ERCP studies using TriNetX continue to be published, and their reported pancreatitis rates already span 1.2% to 18.6% (Supplementary Table S12). Furthermore, every element of the validated definitions is built from diagnosis and procedure codes, encounter settings, and dates. These elements exist in administrative claims and other EHR datasets.

Indication-as-outcome misclassification is therefore a property of how ERCP and its AEs are coded, rather than of TriNetX itself. The same safeguards should transfer to other databases, although they will need to be recalibrated in each.

These findings carry implications for research and practice. Encouragingly, a routinely collected EHR database can closely approximate incidence estimates from protocolized research studies when outcomes are defined with appropriate safeguards, although these require record-level access. Conversely, estimates produced by broad cohort-level definitions, particularly for AEs whose codes double as indications, should be interpreted with caution. For clinicians, real-world ERCP risk estimates increasingly inform consent discussions and quality benchmarking, and their accuracy depends on how outcomes were defined.

This study has many strengths. The protocol and analytic plan were pre-registered before any analysis for this study, ^23^ and we performed real-time logging of more than 300 candidate definitions and report all deviations and infeasibilities—transparency rarely achieved in claims-based validation. The validated definitions and execution log offer a practical path to align claims-based post-ERCP outcomes research with the field’s most rigorously synthesized benchmarks and make this work scalable to other areas of endoscopic and procedural medicine. The reference standard was external. Definitions were calibrated against a published benchmark pooled from more than 2 million patients^1^ rather than against an internal chart-review sample, and the bidirectional containment criterion is more stringent than requiring the cohort estimate to fall within the benchmark interval alone. With 149,136 encounters, cohort CIs were narrow enough that containment could not be achieved through imprecision. Four of five estimable AEs, each with a distinct code set and pathophysiology, met the containment criterion (cholangitis against the observational-study estimate), which makes coincidental agreement unlikely. Perforation, whose codes are rarely used as ERCP indications, behaved as a negative control, with broad and validated estimates converging. Construct validity was further supported by the expected risk gradients in high-risk subgroups and by reproduction of the benchmark severity distribution in two of three strata. The overcount pattern was independently reproduced by a second investigator working only in the cohort-level interface. Finally, the validated definitions are released at the code level, so that any investigator with TriNetX IPD—which can be accessed with a simple data use agreement between TriNetX and the investigator’s institutional research office—can apply them directly.

Several limitations warrant acknowledgment. First, calibration was assessed against a pooled benchmark rather than chart review. Although the trial component of the benchmark reflects rigorous, adjudicated outcome ascertainment, aggregate agreement does not establish patient-level positive predictive value or sensitivity and offsetting false-positive and false-negative events could produce a calibrated rate from an imperfect definition. Second, definitions were refined iteratively against the same benchmark used to judge them, and the cholangitis benchmark was selected during analysis, risking overfitting. Pre-registration, real-time logging of every variant, and a requirement that each refinement rest on a stated clinical rationale mitigate but do not eliminate this risk, and validation in an independent dataset is needed. Third, several framework elements could not be operationalized in claims. Fourth, excluding post-procedural days 0 to 2 for cholangitis and cholecystitis removes indication carry-forward but may miss genuinely early AEs. Fifth, AEs presenting outside the network are not captured, and encounter-type mapping may vary across contributing sites. Sixth, procedure-attributable mortality could not be estimated because death is reported at month-level precision, and the moderate severity stratum undershot the benchmark by 3.7 percentage points. Finally, and most importantly, overall incidences were validated but comparisons between groups were not. As the sex comparison shows, a definition that recovers the correct overall rate may still understate or distort differences between exposure groups, which is the estimand most published TriNetX ERCP studies report. The validated definitions also require record-level data, which most studies using this dataset have failed to access to date.

In conclusion, broad claims-based definitions of post-ERCP AEs overcount events severalfold, in large part because the diagnosis that prompted the procedure is recorded again afterward and counted as a new event. No downstream statistical adjustment can repair this bias. Record-level definitions with explicit temporal, encounter, and denominator safeguards reproduced benchmark incidence for four of five estimable AEs. These definitions are released for use with TriNetX IPD, and their architecture can be adapted to other claims and EHR datasets. Studies that report post-ERCP AEs from coded data should state how they separated the indication from the outcome.

## Data availability

The validated definitions, code lists, encounter-type mapping, and the complete execution log of every candidate definition are provided in the Supplementary Material. The registered protocol is available on the Open Science Framework (https://doi.org/10.17605/OSF.IO/JV7QY). The analytic code is available from the corresponding author upon reasonable request. The individual patient data are not available because of the terms of the data use agreement between the Medical College of Wisconsin and TriNetX.

## Declaration of generative AI use

During the preparation of this work the authors used Claude Opus 5.5 (Anthropic, San Francisco, CA) to outline, edit, and shorten the manuscript. A large language model-based coding agent also supported protocol execution, as described in the Methods. After using these tools, the authors reviewed and edited the content as needed and take full responsibility for the content of the publication.

## Abbreviations

AE: adverse event
BMA: benchmark meta-analysis
CI: confidence interval
CLDA: cohort-level data analytics
EHR: electronic health record
ERCP: endoscopic retrograde cholangiopancreatography
IPD: individual patient data
PEP: post-ERCP pancreatitis

## REFERENCES

1. Bishay K, Meng ZW, Khan R, et al. Adverse Events Associated With Endoscopic Retrograde Cholangiopancreatography: Systematic Review and Meta-Analysis. Gastroenterology 2025;168:568–586.

2. Forbes N, Elmunzer BJ, Keswani RN, et al. Consensus-based development of a causal attribution system for post-ERCP adverse events. Gut 2022;71:1963–1966.

3. Palchuk MB, London JW, Perez-Rey D, et al. A global federated real-world data and analytics platform for research. JAMIA Open 2023;6:ooad035.

4. Stein E, Hüser M, Amirian ES, et al. TriNetX Dataworks-USA: Overview of a Multi-Purpose, De-Identified, Federated Electronic Health Record Real-World Data and Analytics Network and Comparison to the US Census. Pharmacoepidemiol Drug Saf 2025;34:e70198.

5. Chandan S, Desai A, Dahiya DS, et al. Risk of post-sphincterotomy bleeding with antiplatelet and anticoagulant use: a propensity-matched analysis of the U.S. Collaborative Network. Gastrointest Endosc 2023;97:1129–1136.e3.

6. Perisetti A, Goyal H, Sharma N. Clinical safety and outcomes of glucagon use during endoscopic retrograde cholangiopancreatography (ERCP). Endosc Int Open 2022;10:E558–E561.

7. Madi MY, Alsakarneh S, Kilani Y, et al. Patients with cystic fibrosis do not have an increased risk of adverse events after endoscopic retrograde cholangiopancreatography: a propensity-matched analysis. Ann Gastroenterol 2025;38:446–452.

8. Hayat U, Hussain A, Ali H, et al. Post-ERCP Outcomes in Cirrhotic Patients With Thrombocytopenia: A Propensity-Matched Retrospective Comparative Analysis on TriNetX Health Research Database. JGH Open 2026;10:e70418.

9. Dahiya DS, Chandan S, Desai A, et al. Risk of Complications After Endoscopic Retrograde Cholangiopancreatography in Pregnancy: A Propensity-Matched Analysis. Dig Dis Sci 2023;68:4266–4273.

10. Baydoun H, Beran A, Ramai D, et al. Advanced chronic kidney disease increases the odds of ERCP adverse events but not post-ERCP pancreatitis: a propensity-matched analysis of the US Collaborative Network. Surg Endosc 2026;40:404–412.

11. Kazi MAI, Khan J, Mufarrih SM, et al. Protective Impact of GLP-1 Therapy on Post-ERCP Outcomes: A TriNetX Retrospective Cohort Analysis. J Clin Gastroenterol 2026.

12. Saligram S, Lo D, Saul M, Yadav D. Analyses of hospital administrative data that use diagnosis codes overestimate the cases of acute pancreatitis. Clin Gastroenterol Hepatol 2012;10:805–811.e1.

13. Floyd JS, Bann MA, Felcher AH, et al. Validation of Acute Pancreatitis Among Adults in an Integrated Healthcare System. Epidemiology 2023;34:33–37.

14. Smith ZL. Internal Validation is Imperative for Comparative Observational Studies Using TriNetX Cohort Level Data. Am J Gastroenterol 2025;120:2204–2205.

15. Cotton PB, Eisen GM, Aabakken L, et al. A lexicon for endoscopic adverse events: report of an ASGE workshop. Gastrointest Endosc 2010;71:446–454.

16. Cahyadi O, Tehami N, de-Madaria E, Siau K. Post-ERCP Pancreatitis: Prevention, Diagnosis and Management. Medicina (Kaunas) 2022;58:1261.

17. Chen J-J, Wang X-M, Liu X-Q, et al. Risk factors for post-ERCP pancreatitis: a systematic review of clinical trials with a large sample size in the past 10 years. Eur J Med Res 2014;19:26.

18. Syrén E, Eriksson S, Enochsson L, et al. Risk factors for pancreatitis following endoscopic retrograde cholangiopancreatography. BJS Open 2019;3:485–489.

19. Thaker AM, Mosko JD, Berzin TM. Post-endoscopic retrograde cholangiopancreatography pancreatitis. Gastroenterol Rep (Oxf) 2015;3:32–40.

20. 20. ASGE Standards of Practice Committee, Forbes N, Saumoy M, et al. Adverse events associated with endoscopic retrograde cholangiopancreatography and endoscopic retrograde cholangiopancreatography–related procedures. Gastrointestinal Endoscopy 2026;104:532–547.

21. Sendor R, Stürmer T. Core concepts in pharmacoepidemiology: Confounding by indication and the role of active comparators. Pharmacoepidemiol Drug Saf 2022;31:261–269.

22. Horwitz RI, Feinstein AR. The problem of “protopathic bias” in case-control studies. Am J Med 1980;68:255–258.

23. Smith Z. Claims-Based Definitions for Adverse Events After ERCP: A Calibration Study Against Meta-Analytic Benchmarks using TriNetX Research Network Individual-Level Patient Data. Volume 2026: Open Science Framework, 2026.

