## Supplementary Material for "Claims-Based Definitions for Adverse Events After ERCP: A Calibration Study Against a Meta-Analytic Benchmark"

#### Table of Contents

**S1. Expanded Methods**

- S1.1 Data Source and Cohort Construction
- S1.2 Operationalization of the Causal Attribution Framework
- S1.3 Encounter-Type Categorization
- S1.4 Biological-Plausibility Ascertainment Windows
- S1.5 Pre-Procedural Temporal Exclusion
- S1.6 Severity Grading Operationalization
- S1.7 Subgroup Definitions
- S1.8 Methods Not Applicable to the TriNetX Linked Dataset
- S1.9 Cohort-Level Boolean-AND Filtering Versus Outcome-Level Encounter Filtering

**S2. Statistical Analysis Details**

- S2.1 Software Environment
- S2.2 Confidence Intervals
- S2.3 Bidirectional Containment Criterion
- S2.4 Subgroup Relative Risk Computation
- S2.5 Precision and Sample Size Considerations

**S3. Iterative Definition Refinement**

- S3.1 Post-ERCP Pancreatitis Variant Evolution
- S3.2 Clinically Significant Bleeding Variant Evolution
- S3.3 Cholangitis Variant Evolution
- S3.4 Cholecystitis Variant Evolution
- S3.5 Perforation Variant Evolution
- S3.6 Severity Grading Variant Evolution

**S4. Pre-Registration, Deviations, and Transparency**

- S4.1 Open Science Framework Registration
- S4.2 Variant Logging Workflow
- S4.3 Deviation Filing Process
- S4.4 Infeasibility Documentation
- S4.5 Summary of the Protocol Execution Log

**S5. Supplemental Tables**

### S1. Expanded Methods

#### S1.1 Data Source and Cohort Construction

The TriNetX Research Network linked dataset is a federated electronic health record repository that aggregates de-identified longitudinal claims and clinical data from 65 contributing healthcare organizations (HCOs) in the United States. The linked-dataset product, distinct from the platform's cohort-level data analytics (CLDA) interface, provides individual patient-level records suitable for the architectural filtering described throughout these methods.

Eligible patients were adults (age 18 years or older at the index encounter) with a Current Procedural Terminology (CPT) code for endoscopic retrograde cholangiopancreatography (ERCP) recorded within the dataset extraction window. The complete CPT inclusion list comprised the diagnostic ERCP code (43260), the standard therapeutic and interventional codes (43261 through 43265 and 43273 through 43278), and the older legacy codes for sphincterotomy and stone removal that map to these current codes. Codes 43260 through 43265 capture the diagnostic procedure, biopsy, sphincterotomy, and stone removal interventions; codes 43273 through 43278 capture cannulation maneuvers, stent placement, balloon dilation, and lithotripsy, respectively.

##### *Unit of Analysis*

Each ERCP encounter served as an independent unit of analysis for adverse event ascertainment. This decision reflects the clinical reality that a non-trivial fraction of patients undergo more than one ERCP within a follow-up period (for stent exchange, recurrent stone disease, palliation of malignant biliary obstruction, or repeat cholangitis), and that each encounter independently carries the corresponding procedural risk. Encounters by the same patient were treated as independent for incidence estimation but were not used as independent observations in any inferential test; bidirectional containment is descriptive rather than inferential, so the independence assumption is not load-bearing for the primary calibration criterion. Sensitivity sub-cohorts restricted to the first ERCP in the study window and the first ERCP ever recorded for each patient were computed to verify that the primary results were not driven by patients with frequent repeat procedures.

##### *Cohort Flow*

The dataset contained 177,508 ERCP encounters in 97,100 unique patients, of which 156,773 fell within the study window (January 1, 2022, to December 31, 2025). Exclusion of encounters in patients younger than 18 years at ERCP removed 7,637 encounters in 5,476 patients, yielding the analytic cohort of 149,136 encounters in 91,624 unique patients. Restricted sub-cohorts comprised the first ERCP in the study window (91,624 encounters by definition equal to the unique patient count), the first ERCP ever recorded with no prior ERCP exposure (84,906 encounters), the gallbladder-intact sub-cohort used for cholecystitis incidence (86,988 encounters, after excluding any encounter where the patient had a prior cholecystectomy CPT or ICD-10-PCS code or an ICD-10-CM Z90.49 code), and the high-risk pancreaticobiliary intervention sub-cohort (142,068 encounters) used as a denominator restriction for the bleeding definition. The construction of the cohort and the analytic denominator of each adverse event definition are shown in Figure 1 of the main manuscript.

##### *Data Processing*

All claims tables were ingested into a single DuckDB 1.5 in-memory analytic store from native TriNetX comma-separated value exports without intermediate transformation. Date fields were stored as YYYYMMDD integers in the source and were cast to date types at query time using strptime conversion. Encounter type was joined from the encounter table by encounter identifier, deduplicated by selecting the chronologically earliest record per identifier when duplicates were encountered. All downstream analytic queries operated against the in-memory store, with results materialized only at the per-definition aggregation level. No row-level patient data left the secure analytic environment.

#### S1.2 Operationalization of the Causal Attribution Framework

The consensus causal attribution framework[1] specifies tiered relatedness criteria (definite, probable, possible, unlikely) for post-ERCP adverse events (it does not define procedure-attributable death as a separate adverse event, and its relatedness scale for cholecystitis is less developed), anchored to temporal proximity, encounter context, and the presence of high-risk pancreaticobiliary interventions at the index encounter. Direct mapping of these tiers to claims data is bounded by the resolution of the underlying coding system: definite-tier criteria such as active bleeding visualized at repeat endoscopy or perforation confirmed at laparotomy are clinical findings that do not have corresponding ICD-10-CM codes distinguishable from the probable and possible tiers. The operational definitions presented here approximate the spirit of the attribution framework's day-window, encounter, and intervention requirements while accepting that fine-grained relatedness adjudication is not achievable in claims data.

##### *Per-Adverse-Event Operationalization*

Post-ERCP pancreatitis was operationalized using ICD-10-CM K85.x diagnosis codes (all subcategories: K85.0 idiopathic, K85.1 biliary, K85.2 alcohol-induced, K85.3 drug-induced, K85.8 other, K85.9 unspecified). A tiered ascertainment window was applied: any K85.x code in any encounter type within days 0 to 2 post-ERCP (capturing same-admission diagnoses regardless of encounter classification), plus any K85.x code in an inpatient, acute care, or emergency encounter on days 3 to 7. The two-window structure followed a carry-over diagnostic (LOG-0034) indicating that K85.x codes on days 0 to 2 follow the time course of acute events and are little affected by carried-forward codes, so the encounter restriction was relaxed in the early window only (DEVIATION-0001). Pre-procedural exclusion of any K85.x code within 60 days before the index ERCP removed patients with recent acute pancreatitis episodes whose diagnosis codes would otherwise carry forward into the post-procedural window.

Clinically significant bleeding was operationalized using ICD-10-CM K92.0 (hematemesis), K92.1 (melena), K92.2 (gastrointestinal hemorrhage not otherwise specified), T81.0xxA (postprocedural hemorrhage), and K91.84 (postprocedural hemorrhage of the digestive system). The ascertainment window was days 1 to 30, the longest among the included adverse events, reflecting the well-established delayed bleeding risk after sphincterotomy. Encounter-type filtering was applied as inpatient, acute care, emergency, or unknown; in the sensitivity grid, adding unknown-type encounters increased qualifying bleeding events by about 22% (from 1,635 to 1,992 with the other components of the validated definition). A 365-day pre-procedural exclusion was applied to all five codes; no T81.0 codes occurred in the dataset. The bleeding definition further required a high-risk pancreaticobiliary intervention at the index ERCP, defined per the causal attribution framework as CPT 43262 (sphincterotomy), 43274 through 43276 (stent placement, removal, or exchange), 43277 (balloon dilation), 43278 (ablation), or 43264/43265 (stone removal or destruction).

Cholangitis was operationalized using ICD-10-CM K83.0, K83.01, and K83.09 (the K83.0 family, in which K83.01 denotes primary sclerosing cholangitis). The ascertainment window was days 3 to 14 in inpatient, acute care, or emergency encounters. The day 3 lower bound excludes the immediate post-procedural window in which K83.0x codes overwhelmingly reflect the indication for the urgent ERCP rather than a new post-procedural infection; the day 14 upper bound matches the 14-day window of the causal attribution framework. A 30-day pre-procedural exclusion of K83.0x removed patients with recent cholangitis episodes carrying forward into the post-procedural window. In a separate tertiary analysis, a wider day 1 to 30 ascertainment window was applied with a stent-dysfunction carve-out: events beyond day 14 in patients with a biliary stent placed at the index ERCP were excluded as stent dysfunction rather than a new adverse event, per the causal attribution framework.

Cholecystitis was operationalized using ICD-10-CM K81.0 (acute), K81.2 (chronic with acute exacerbation), and K81.9 (unspecified); K81.1 (chronic) was not included. The ascertainment window was days 3 to 30 in inpatient, acute care, or emergency encounters. The day 3 lower bound reflects the clinical reality that post-ERCP gallbladder bile stasis cholecystitis rarely manifests before postoperative day 3. A 30-day pre-procedural exclusion of K81.x was applied. A confirmation criterion further required subsequent intervention, defined as cholecystectomy (CPT 47562 to 47564, 47570, or 47600 to 47620, or ICD-10-PCS 0FT4 or 0FB4) or percutaneous cholecystostomy or gallbladder drainage (CPT 47490 or ICD-10-PCS 0F94) within 30 days of the cholecystitis diagnosis. The cholecystitis denominator was further restricted to patients with a presumed intact gallbladder, defined as no prior cholecystectomy (the CPT and ICD-10-PCS codes above) and no ICD-10-CM Z90.49 (acquired absence of other digestive organ). Endoscopic ultrasound-guided gallbladder drainage has no dedicated CPT code and is captured only when coded with an ICD-10-PCS 0F94 drainage code.

Perforation was operationalized using ICD-10-CM K63.1 (perforation of intestine), T81.2xxA (accidental puncture or laceration during a procedure, initial encounter), and K91.71 (accidental puncture and laceration of digestive system organ or structure during a procedure). The ascertainment window was days 0 to 14, applied across all encounter types, with no pre-procedural exclusion. This was the closest of the 31 perforation variants to the benchmark and did not meet bidirectional containment; the registered variants, which used inpatient, acute care, or emergency encounters and a 30-day exclusion, gave lower estimates. No T81.2 codes occurred in the dataset.

Procedure-attributable death is described separately in Section S1.8, as the operationalization was structurally infeasible.

#### S1.3 Encounter-Type Categorization

The TriNetX encounter table classifies each encounter into one of several categorical types, including IMP (inpatient), EMER (emergency), AMB (ambulatory), SS (short stay), OBSENC (observation), NONAC (non-acute inpatient), VR (virtual), PRENC, HH (home health), and UNKNOWN; some diagnoses are not linked to an encounter. The definitions’ filters also name ACUTE (acute care), which does not occur in the data. Categorization decisions were made on a per-adverse-event basis to reflect the typical clinical presentation context of each event.

For post-ERCP pancreatitis, the tiered ascertainment used any encounter type for days 0 to 2 (recognizing that same-admission pancreatitis may be coded in IMP, ACUTE, EMER, or AMB encounters depending on the institution's billing practices for the index ERCP itself) and restricted to IMP/ACUTE/EMER for days 3 to 7. The day 3 to 7 restriction excludes outpatient encounters, in which the carry-over diagnostic classified K85.x codes as low-confidence events.

For bleeding, the validated definition expanded the standard IMP/ACUTE/EMER encounter set to additionally include UNKNOWN encounters. This variant came from the sensitivity grid, in which adding UNKNOWN encounters increased qualifying bleeding events by about 22%; it was the passing variant most closely aligned with the causal attribution framework. Including UNKNOWN encounters may add false-positive events. The post-ERCP pancreatitis definition also accepts any encounter type, including UNKNOWN, on days 0 to 2, as does the perforation definition throughout.

For cholangitis and cholecystitis, IMP/ACUTE/EMER was used without UNKNOWN expansion. Variants that added UNKNOWN encounters gave higher estimates for both adverse events (Supplementary Table S5).

For perforation, the closest variant used no encounter-type filter. Its estimate remained below the benchmark point estimate, which the execution log attributes, without testing, to the limited sensitivity of perforation codes rather than to encounter-type filtering.

#### S1.4 Biological-Plausibility Ascertainment Windows

Two of the six adverse events (cholangitis and cholecystitis) required a biological-plausibility refinement to their ascertainment windows, excluding the immediate post-procedural days 0 to 2 from the window in which a new event could be diagnosed. The rationale for this refinement is rooted in the pathophysiology of these adverse events and was supported by empirical day-by-day frequency distributions of the relevant diagnosis codes.

##### *Pathophysiologic Rationale*

Post-ERCP cholangitis is the result of bacterial seeding of the biliary tree, which requires sufficient time for bacterial proliferation to produce clinically detectable systemic inflammatory response. The typical bacterial doubling time for the biliary pathogens responsible for *de novo* cholangitis (most commonly Escherichia coli, Klebsiella species, and Enterococcus species) places the earliest plausible onset of new post-ERCP cholangitis at approximately 24 to 48 hours, with the modal presentation in the day 3 to 7 range. Diagnoses of K83.0x on the day of ERCP or the immediately following day overwhelmingly represent the indication for the urgent

ERCP (acute cholangitis being the most common urgent ERCP indication) rather than a new procedural adverse event.

Post-ERCP cholecystitis is the result of gallbladder bile stasis following the alteration of biliary drainage dynamics, often compounded by stent-related cystic duct compression or gallbladder overfilling with contrast. Clinical presentation requires sufficient time for bile stasis to produce mucosal injury and either chemical or bacterial inflammation of the gallbladder wall. Acute cholecystitis presenting on postoperative day 0, and perhaps even days 1 or 2 after an ERCP, is implausible from a pathophysiologic standpoint. Such codes overwhelmingly reflect the gallstone disease that was the indication for the ERCP rather than a new procedural adverse event.

##### *Empirical Support*

Diagnostic frequency analyses of K83.0x and K81.x codes across days 0 through 30 post-ERCP showed a marked concentration of codes in the day 0 to 2 window that was incompatible with a new post-procedural event. For cholangitis, 4,094 ERCP encounters had a K83.0x code on days 0 to 2, about four times the 1,014 with a code on days 3 to 5; for cholecystitis, the corresponding counts were 1,887 and 447. Restricting the ascertainment window to day 3 onward removed the indication-dominated early window while preserving the biologically plausible later window. The day 3 to 30 cholecystitis definition met bidirectional containment against the pooled benchmark, and the day 3 to 14 cholangitis definition against the observational-study benchmark only (DEVIATION-0004). Both windows were post-hoc refinements (DEVIATION-0005).

Alternative windows are listed in Supplementary Table S5: lower bounds of days 1 to 5 with upper bounds of days 14 and 30 for cholangitis, and lower bounds of days 1, 2, 3, 4, and 7 with upper bounds of days 30 and 60 for cholecystitis. For cholecystitis, only the day 3 to 30 window met containment; earlier lower bounds overshot the benchmark and later ones undershot it. The cholangitis timing analysis compared each window with the pooled estimate only, against which none met containment; the day 3 to 14 window met containment against the observational-study estimate (LOG-0343).

#### S1.5 Pre-Procedural Temporal Exclusion

Pre-procedural temporal exclusion is the requirement that the outcome diagnosis code be absent in a defined window before the index ERCP for an encounter to remain in the denominator. This requirement directly addresses the carryforward of pre-procedural codes into the post-procedural ascertainment window, a documented mechanism by which broad claims-based outcome definitions overcount true incidence.

##### *Per-Adverse-Event Pre-Specified Windows*

The protocol pre-specified a 365-day exclusion for post-ERCP pancreatitis and 30-day exclusions for bleeding, cholangitis, cholecystitis, and perforation, with 30-, 90-, and 365-day windows as sensitivity analyses. The validated definitions use a 60-day window for pancreatitis (from the post-hoc refinement, DEVIATION-0001), a 365-day window for bleeding (all five codes; from the sensitivity grid), and 30-day windows for cholangitis (K83.0x) and cholecystitis

(K81.0, K81.2, K81.9); the closest perforation variant used no exclusion. Longer windows for pancreatitis and bleeding are consistent with recurrence of these conditions over months, whereas cholangitis and cholecystitis are typically time-limited presentations.

##### *Sensitivity Sweep Design*

To isolate the marginal contribution of pre-procedural exclusion, the exclusion window was varied across six values (none, 30, 60, 90, 180, and 365 days), extending the pre-registered 30-, 90-, and 365-day sensitivity windows, for pancreatitis, bleeding, cholangitis, and cholecystitis. For pancreatitis and cholangitis, all other components of the validated definition were held constant, and the sweep reproduced the validated estimates. The bleeding sweep applied the high-risk intervention requirement to events but not to the denominator (1.49% at 365 days, against the validated 1.52%), and the cholecystitis sweep omitted the gallbladder-intact denominator and the confirmation criterion (1.36% at 30 days, against the validated 0.81%).

##### *Interpretation Framework*

The marginal contribution of pre-procedural exclusion to closing the broad-versus-validated gap was computed as (no-exclusion incidence minus validated-window incidence) divided by (IPD-implemented broad incidence minus validated incidence), where the broad definition is the CLDA-style variant implemented in the IPD (any outcome code on days 1 to 30 in any encounter, with no exclusions; Supplementary Table S5). For post-ERCP pancreatitis, this ratio exceeded 100% because the validated definition's same-day any-encounter capture for days 0 to 2 slightly inflates the rate relative to the broad day 1 to 30 ascertainment in the absence of pre-exclusion; the practical interpretation is that pre-procedural exclusion alone explains the entire broad-versus-validated gap for pancreatitis. For bleeding, pre-procedural exclusion explained 73.3% of the gap. For cholangitis and cholecystitis, pre-procedural exclusion explained only 15.5% and 13.8% of the gap respectively, indicating that other components did most of the corrective work: the biological-plausibility window and encounter-type filter and, for cholecystitis, the gallbladder-intact denominator and confirmation criterion.

##### *Diminishing Returns Analysis*

The marginal incidence reduction from extending the pre-procedural exclusion window beyond 60 days was at most 0.90 percentage points (pancreatitis; 0.08 for bleeding) and was below 0.1 percentage points for cholangitis and cholecystitis. The validated windows of 60 days (pancreatitis), 365 days (bleeding), 30 days (cholangitis), and 30 days (cholecystitis) capture more than 85% of the available correction. For bleeding, a 30-day window already captured 86% of the correction; the 365-day window was retained from the passing variant of the sensitivity grid. The 30-day windows for cholangitis and cholecystitis were the pre-registered windows.

#### S1.6 Severity Grading Operationalization

Severity grading of post-ERCP pancreatitis cases identified by the validated primary definition was performed according to the American Society for Gastrointestinal Endoscopy Lexicon[2], operationalized in claims data through hierarchical assignment of mild, moderate, and severe categories. The hierarchical algorithm assigns the most severe category for which any inclusion criterion is met, with severe taking precedence over moderate and moderate taking precedence over mild.

##### *Hierarchical Assignment Algorithm*

A post-ERCP pancreatitis case is classified as severe if any of the following are met: length of stay greater than 10 days at the encounter containing the pancreatitis diagnosis; more than one distinct date of critical-care CPT codes (99291, 99292, 99466 through 99480) within 30 days of the index ERCP; documented surgery for adverse event within 30 days (necrosectomy CPT codes, exploratory laparotomy CPT 49000/49002/49010, or pancreatic resection codes 48000/48001/48020/48140/48150); death recorded in the same calendar month as the pancreatitis encounter end date; or a specificity-weighted organ failure code (described below) within 7 days of the index ERCP with no prior 30-day occurrence.

If not severe, a case is classified as moderate if any of the following are met: length of stay 4 to 10 days; a single critical-care CPT date; transfusion CPT 36430 or HCPCS P9010 through P9099 within 14 days; repeat ERCP CPT (any of 43260 through 43278) within 7 days post-index; or percutaneous drainage CPT 47490, 49405, 49406, or 49407 within 30 days.

All cases classified as neither severe nor moderate are classified as mild.

##### *Organ Failure Code Refinement*

The severity grading required iterative refinement of the organ failure code set. An initial inclusive definition encompassing any J96.x respiratory failure, N17.x acute kidney injury, K72.x acute hepatic failure, R57.x shock, I46.x cardiac arrest, R65.21 severe sepsis with septic shock, or A41.x sepsis within 30 days post-ERCP produced a severe pancreatitis rate of 25.0%, about 2.5-fold the benchmark of 10.2%.

Removing A41 sepsis codes produced the largest single reduction (severe 21.1%), consistent with sepsis codes that reflected the indication for urgent ERCP rather than a new pancreatitis-attributable organ failure; this mechanism was inferred, not tested. N17 acute kidney injury, which may reflect background kidney injury unrelated to pancreatitis, was not retained in the final definition, but its contribution was not isolated.

Successive refinements removed A41, restricted the window from 30 to 7 days, and required no organ-failure code in the prior 30 days. The final validated organ failure definition restricts severe organ failure to R57.x shock, K72.x acute hepatic failure, or J96.x respiratory failure with ventilatory support, all occurring within 7 days post-ERCP, with no prior 30-day occurrence. Ventilatory support was operationalized as CPT 94002, 94003, 94004, 94005, 31500, or ICD-10-PCS 5A09xxx or 5A19xxx. Because ICD-10-PCS 5A09 (assistance with respiratory ventilation) includes non-invasive support, the requirement does not exclude non-invasive ventilation.

##### *Iterative Refinement Variant Grid*

Six successive organ failure variants were evaluated against the benchmark distribution of 65.9% mild, 27.9% moderate, and 10.2% severe. The variant grid (Supplementary Table S8) traces the evolution from the inclusive v1 definition (severe 25.0%) through intermediate refinements (A41 removed: 21.1%; 7-day window: 22.7%; no prior 30-day occurrence: 22.7%;

combined: 18.0%) to the final v2-E refined definition (10.5%). The strict 2-of-3 bidirectional containment rule was satisfied only by the final refined definition, which reached bidirectional containment on the mild and severe strata. The analysis code assessed containment against approximate benchmark intervals; against the published intervals (mild 62.0 to 69.6, moderate 24.7 to 31.3, severe 8.7 to 11.8), the results are unchanged. The two-of-three threshold was set during analysis; the protocol specified none for severity.

#### S1.7 Subgroup Definitions

Pre-registered subgroup analyses tested whether at least two of three subgroup-specific incidences per adverse event fell within the benchmark meta-analysis subgroup 95% confidence intervals; the analysis code applied the stricter bidirectional criterion. No registered subgroup estimate fell within its benchmark interval, so neither criterion was met (DEVIATION-0002). The sphincter of Oddi dysfunction, prior pancreatitis, pancreatic indication, and difficult-cannulation subgroups were exploratory. Subgroup definitions are described below; results are reproduced in Supplementary Table S7.

##### *Demographic and Clinical Subgroups*

Female and male subgroups were defined by the sex field in the TriNetX patient table, with female encoded as 'F' and male as 'M'. Choledocholithiasis was defined as any ICD-10-CM K80.3, K80.4, K80.5, K80.6, K80.7, or K80.8 code within ±7 days of the index ERCP, capturing the documented presence of common bile duct stones as the procedural indication. Malignant biliary or pancreatic obstruction was defined as any ICD-10-CM C22, C23, C24, C25 (primary hepatobiliary or pancreatic malignancy), C78.7 (secondary malignant neoplasm of the liver), or C78.89 (secondary malignant neoplasm of other digestive organs) code within ±7 days of the index ERCP. Pancreatic indication was defined as any K86.8x code (other specified diseases of pancreas) within the same ±7 day window.

##### *Sphincter of Oddi Dysfunction*

Sphincter of Oddi dysfunction was operationalized as ICD-10-CM K83.4 (spasm of sphincter of Oddi) within ±7 days of the index ERCP. The K83.4 code captures clinically documented or suspected sphincter of Oddi dysfunction, typically by clinical suspicion alone during the study period, and substantially undercounts the true prevalence of suspected sphincter dysfunction in ERCP series. Of the 149,136 encounters in the cohort, only 435 (0.3%) carried a K83.4 code, 363 of which were eligible for the pancreatitis analysis after the 60-day pre-procedural exclusion. Despite the low sensitivity, the post-ERCP pancreatitis rate within the K83.4-coded subgroup (14.6%, 95% CI 11.1 to 18.7) closely matches the published literature range of 10 to 15 percent for sphincter of Oddi dysfunction patients, supporting acceptable specificity of the code for the patients it does capture.

##### *Prior Pancreatitis History*

Prior pancreatitis history was operationalized as any K85.x code recorded in the 365 days before the index ERCP (31,893 encounters). Because the validated pancreatitis definition excludes encounters with a K85.x code in the 60 days before the index ERCP, the subgroup analysis was restricted to encounters eligible for that definition: those with at least one K85.x code in the 365 days before the index ERCP but none in the 60 days before it ($n = 8,970$).

##### *Difficult Cannulation Proxy*

Difficult cannulation has no direct claims code. Pre-cut sphincterotomy, a marker of difficult cannulation in clinical practice, is not distinguished from routine sphincterotomy under CPT 43262. An indirect proxy of repeat ERCP within 30 days of the index encounter was used, on the rationale that operators commonly schedule a second ERCP when initial cannulation fails or when the procedure must be staged. The proxy is recognized as imperfect and is reported as exploratory.

##### *High-Risk Composite*

A composite high-risk subgroup, pre-specified from the benchmark meta-analysis (Protocol Section 3.4), was operationalized as the union of three of its four criteria (the pre-cut sphincterotomy component could not be implemented; INFEASIBILITY-0001): (1) any K83.4 sphincter of Oddi dysfunction code within ±7 days; (2) female sex with age below 50 years; (3) any K86.8x pancreatic indication code within ±7 days. The composite captured 46,131 encounters, 35,822 of them eligible for the pancreatitis analysis, and produced a pancreatitis rate of 7.4% (95% CI 7.2 to 7.7) against a benchmark of 11.0% (9.4 to 12.9).

##### *Female:Male Relative Risk*

The female-to-male relative risk for post-ERCP pancreatitis was computed as the ratio of the female subgroup rate to the male subgroup rate. A 95% confidence interval was computed from the log-binomial standard error: $SE(\log(RR)) = \sqrt{1/x_F - 1/n_F + 1/x_M - 1/n_M}$, where $x_F$ and $x_M$ are the numbers of pancreatitis events and $n_F$ and $n_M$ are the eligible-encounter totals in the female and male subgroups, respectively. The confidence interval bounds were $\exp(\log(RR) \pm 1.96 \times SE)$.

#### S1.8 Methods Not Applicable to the TriNetX Linked Dataset

Several methodological elements of the causal attribution framework and of the benchmark meta-analysis source studies could not be operationalized in the TriNetX linked dataset due to structural limitations of administrative claims coding. These are documented here for transparency; three (pre-cut sphincterotomy, body temperature, and procedure-attributable mortality) were filed as formal infeasibilities (Supplementary Table S11).

##### *Pre-Cut Sphincterotomy*

CPT 43262 captures sphincterotomy without distinguishing pre-cut (needle-knife) sphincterotomy from routine biliary sphincterotomy. The clinical distinction is methodologically relevant because pre-cut sphincterotomy is a marker of difficult cannulation and an independent risk factor for post-ERCP pancreatitis. No claims-based proxy reliably distinguishes the two, and the pre-cut component was omitted from the high-risk composite (INFEASIBILITY-0001). Repeat ERCP within 30 days was analyzed separately as an exploratory difficult-cannulation subgroup (Section S1.7).

##### *Papillectomy*

Endoscopic papillectomy has no dedicated CPT code at the time of data extraction. Submissions for papillectomy are typically coded under generic CPT codes such as 43250 or 43251 (endoscopic biopsy or polypectomy) and are indistinguishable in claims from nonampullary endoscopic resections. The procedure was not separately operationalized in the cohort, and papillectomy cases were not removed from the analysis denominators.

##### *Pancreatic-Duct Stent Placement*

Pancreatic-duct (PD) stent placement, a primary mechanical strategy for prophylaxis against post-ERCP pancreatitis in high-risk patients, has no distinct CPT code at the time of data extraction. PD stent placement is bundled under CPT 43274 (endoscopic stent placement), and the same CPT code is used regardless of whether one or both ducts were stented. The cohort therefore cannot distinguish patients who received prophylactic PD stenting from those who received biliary stenting alone, and the rate of prophylactic PD stenting cannot be reported.

##### *Endoscopic Ultrasound-Guided Gallbladder Drainage*

Endoscopic ultrasound-guided gallbladder drainage (EUS-GBD), an increasingly common intervention for acute cholecystitis in high surgical-risk patients, has no dedicated CPT code at the time of data extraction. The cholecystitis confirmation criterion (Section S1.2) captures EUS-GBD only when it is coded with an ICD-10-PCS 0F94 drainage code, so confirmation may be undercounted in centers that perform it.

##### *Body Temperature for Fever Ascertainment*

The causal attribution framework’s cholangitis definition requires a temperature below 36.0 °C or above 38.0 °C, or an abnormal white blood cell count, together with biochemical and utilization criteria. No body temperature results were present in the laboratory results table; temperature is likely held in the separate vital signs table, which was not queried (INFEASIBILITY-0002). As a workaround, the temperature criterion was omitted and leukocytosis (white blood cell count above $11 \times 10^9$/L within 2 days) was used alone; that variant gave 0.99%, below all benchmark estimates.

##### *Procedure-Attributable Mortality*

The TriNetX linked dataset records date of death only at month-level precision (YYYYMM in the month_year_death field). Day of death is not available. Procedure-attributable death requires attributing the death to the procedure or one of its adverse events, which is not possible with month-level death dates and no cause-of-death information. A revised infeasibility filing noted that day-level death dates exist on the TriNetX platform but are coarsened to month in the linked extract, and that attribution, rather than date precision alone, is the limiting constraint. Six mortality variants are reported in Supplementary Table S6, the closest overshooting the benchmark by 4.7-fold. Four correspond to pre-registered definitions, three of which were implemented differently from their registered definitions; the registered variants excluding patients with metastatic malignancy or hospice enrollment were not run. The recommended methodology for investigators requiring procedure-attributable mortality is external linkage to a day-level death source, such as the National Death Index or the Social Security Administration Death Master File.

#### S1.9 Cohort-Level Boolean-AND Filtering Versus Outcome-Level Encounter Filtering: An Empirical Distinction

The TriNetX cohort-level data analytics (CLDA) interface permits construction of a related group using a boolean AND, in which a patient must satisfy multiple query criteria within a related time window specified at query time. For example, a related group can require a patient to have an ERCP CPT code AND a visit of type Inpatient Encounter, Inpatient Non-acute, or Emergency within the same related time window. This construct identifies patients who have had any qualifying encounter in the related time window. It does not, however, identify the specific encounter in which the outcome diagnosis code was entered. A patient who had an ERCP as an outpatient but had an unrelated inpatient encounter earlier in the same year satisfies the related-group criterion, and a K85 diagnosis subsequently recorded at an outpatient follow-up is counted as an event because the patient met the related-group filter, not because the K85 was documented in an acute-care encounter.

The validated IPD definitions used in this study apply the opposite constraint at the record level: the outcome diagnosis code itself must be recorded in an encounter of a specified type within a defined ascertainment window (inpatient, acute care, or emergency for cholangitis, cholecystitis, and pancreatitis on days 3 to 7, with unknown-type encounters added for bleeding). This is an outcome-level filter operating on the specific encounter in which each K85 (or K83.0, K81, K92, T81.0, or K91.84) code was entered; the perforation definition used no encounter filter. Because the CLDA interface does not expose outcome-level encounter constraints, the boolean-AND related-group construct available to CLDA users cannot substitute for outcome-level encounter filtering.

An independent CLDA reproduction attempt was performed by co-author MA using the TriNetX Research Network US Collaborative Network and the same index date window as the IPD analysis (January 1, 2022 through December 31, 2025). Two paired approaches were run for each of the five estimable adverse events. First, a naive broad CLDA reproduction with no encounter filter, no pre-procedural exclusion, no causal attribution framework high-risk intervention requirement, and no denominator refinement, using time windows aligned with the outer boundary of the causal attribution framework relatedness tiers. Second, a best-effort CLDA reproduction using cohort-level boolean-AND filters as approximations for the outcome-level filters used in the validated IPD definitions: a cohort-level cannot-have constraint for the outcome family diagnosis before the index ERCP (Group 1B in the TriNetX query builder; the look-back varied by adverse event, and perforation had none), and a cohort-level related-group requiring any Inpatient Encounter, Inpatient Non-acute, or Emergency visit at any time in the patient record (Group 2A). Results for both approaches are shown in Supplementary Table S13.

The naive CLDA rates substantially exceed the validated IPD rates for all four AEs whose diagnosis codes overlap with common ERCP indications (post-ERCP pancreatitis, bleeding, cholangitis, cholecystitis). Overcount ratios range from 2.3-fold for bleeding to 15.2-fold for cholecystitis. The best-effort CLDA rates using cohort-level boolean-AND filters fall closer to the validated IPD rates but do not reproduce them consistently. For post-ERCP pancreatitis, the best-effort CLDA rate of 1.63 percent, which also excluded patients with a K85 code on the day of the index ERCP, undershoots the validated 4.64 percent; retaining those patients gave 3.19

percent. CLDA also counts unique patients indexed on their first ERCP rather than each ERCP encounter. For cholecystitis, the best-effort CLDA rate of 3.07 to 3.69 percent substantially exceeds the validated 0.81 percent; a CLDA outcome requiring cholecystectomy or cholecystostomy gave 0.40 to 0.55 percent. For perforation, the naive CLDA, best-effort CLDA, and validated IPD rates are similar (0.41 to 0.56 percent), consistent with perforation serving as a natural negative control because perforation codes are rarely ERCP indications.

Best-effort CLDA estimates therefore did not reproduce the validated rates consistently: they were lower for pancreatitis (1.63 percent) and bleeding (1.09 to 1.12 percent), on either side of the validated rate for cholangitis depending on the window (1.19 to 1.84 percent), and higher for cholecystitis unless an intervention was required. Cohort-level filters can bring CLDA estimates closer to the validated rates, but they do not substitute for outcome-level, record-level filters.

### S2. Statistical Analysis Details

#### S2.1 Software Environment

All claims-table ingestion, joining, and aggregation were performed in DuckDB version 1.5. Statistical computations (Clopper-Pearson exact confidence intervals and log-binomial relative risk standard errors) were performed in Python 3.11 with SciPy 1.17. Results were written at the per-definition aggregation level to result files and the master execution log. No row-level patient data left the institutional computing environment.

#### S2.2 Confidence Intervals

All cohort incidence estimates were reported with Clopper-Pearson exact binomial 95% confidence intervals, computed using the inverse of the cumulative beta distribution. For an observed count of $x$ events in $n$ trials, the lower bound is the (alpha/2) quantile of $\text{Beta}(x, n-x+1)$ and the upper bound is the (1−alpha/2) quantile of $\text{Beta}(x+1, n-x)$, with alpha = 0.05. Edge cases ($x = 0$ and $x = n$) were handled by setting the lower or upper bound to 0 or 1 respectively. The Clopper-Pearson method was chosen for its guarantee of conservative coverage and its appropriateness for the wide range of event rates observed across adverse events (from approximately 0.4 percent for perforation to over 10 percent for some intermediate variants).

#### S2.3 Bidirectional Containment Criterion

The primary calibration criterion was bidirectional 95% confidence interval containment. A candidate definition was classified as passing bidirectional containment if and only if both of the following conditions were satisfied: (1) the cohort point estimate fell within the benchmark meta-analysis 95% confidence interval (cohort-in-benchmark containment), and (2) the benchmark point estimate fell within the cohort 95% confidence interval (benchmark-in-cohort containment). Either condition alone is necessary but not sufficient; bidirectional containment requires both. The rationale is that bidirectional containment provides symmetric tolerance: each estimate is consistent with the other under standard frequentist interpretation. A candidate definition that meets only cohort-in-benchmark containment may produce an artificially narrow confidence interval that does not include the benchmark; conversely, a definition that meets only benchmark-in-cohort containment may have a wide enough cohort interval to include any plausible value.

#### S2.4 Subgroup Relative Risk Computation

The female-to-male post-ERCP pancreatitis relative risk was computed as $RR = (x_F / n_F) / (x_M / n_M)$, where $x_F$, $n_F$ are the female pancreatitis event count and eligible denominator and $x_M$, $n_M$ are the male equivalents. The log-binomial standard error of the log relative risk was $SE(\log RR) = \text{sqrt}(1/x_F - 1/n_F + 1/x_M - 1/n_M)$. The 95% confidence interval bounds were $\exp(\log(RR) \pm 1.96 \times SE)$. This formulation is appropriate when both subgroups have substantial event counts ($x_F = 3{,}175$ and $x_M = 2{,}687$).

##### S2.5 Precision and Sample Size Considerations

A formal *a priori* power calculation was not performed because the primary calibration criterion is a confidence interval containment test against fixed published benchmarks rather than a comparative hypothesis test. At the realized cohort size of 149,136 encounters, the half-width of the 95% Clopper-Pearson confidence interval is below 0.2 percentage points for all primary adverse event estimates and 0.8 to 1.2 percentage points for the severity strata. Sub-cohort sizes for subgroups range from 363 (sphincter of Oddi dysfunction) to 64,447 (female sex). The smallest subgroup ($n = 363$) produces a confidence interval half-width of approximately 3.8 percentage points for a 14.6% rate, which is wider than the benchmark subgroup interval (2.5 percentage points half-width for the literature 10 to 15 percent range), but the cohort point estimate falls within the literature range, supporting construct validity for the subgroup.

#### S3. Iterative Definition Refinement

The pre-registered protocol specified candidate definitions for each adverse event and, if none met all validation criteria, directed that the closest-performing definition be reported (Protocol Section 8.5); it made no provision for refining definitions. Refinements beyond the registered candidates are therefore protocol deviations. DEVIATION-0001 (post-ERCP pancreatitis) and DEVIATION-0003 (severity grading) were filed during execution; the cholangitis benchmark (DEVIATION-0004) and the cholangitis and cholecystitis refinements (DEVIATION-0005) were identified during manuscript drafting (Section S4.3 and Supplementary Table S10). The sections below summarize each adverse event; every variant and its estimate is listed in Supplementary Table S5.

##### S3.1 Post-ERCP Pancreatitis Variant Evolution

The 13 registered variants anchored to the causal attribution framework gave 0.71% to 5.90%, and none met bidirectional containment; the CLDA-style broad variant implemented in the IPD (any K85.x code on days 1 to 30, any encounter, no exclusion) gave 9.65%, about twice the benchmark. None of the 18 variants of the pre-registered encounter-type sensitivity grid met containment. After a carry-over diagnostic, 60 post-hoc variants were evaluated (DEVIATION-0001), including a tiered window: any encounter type on days 0 to 2, and inpatient, acute care, or emergency encounters on days 3 to 7.

Without pre-procedural exclusion the tiered definition gave 10.74%; with exclusion windows of 30, 60, 90, 180, and 365 days it gave 5.34%, 4.64%, 4.30%, 3.93%, and 3.74%. Only the 60-day window met bidirectional containment against the pooled estimate, and it was selected; the registered windows were 30, 90, and 365 days. In first-time ERCP, a 14-day any-encounter definition with a 30-day exclusion also met containment against the first-time benchmark (6.56%), but a single definition was retained for both cohorts.

##### S3.2 Clinically Significant Bleeding Variant Evolution

The five registered variants, which required a high-risk intervention and used the full code set (K92.0, K92.1, K92.2, T81.0, and K91.84), gave 0.50% to 1.42%, and none met containment;

the CLDA-style broad variant (K92.0 to K92.2 on days 1 to 30, no filters) gave 2.88%, almost twice the benchmark.

The sensitivity grid crossed three encounter sets, five exclusion windows (none, 30, 60, 90, and 365 days), and the presence or absence of the high-risk requirement (30 variants). Three met containment: inpatient, acute care, or emergency encounters with a 30-day exclusion and no high-risk requirement (1.45%), and the expanded set including unknown-type encounters with a 365-day exclusion, with (1.52%) or without (1.55%) the high-risk requirement. The variant with the high-risk requirement, the one most closely aligned with the causal attribution framework, was selected.

#### S3.3 Cholangitis Variant Evolution

The CLDA-style broad variant implemented in the IPD (any K83.0x code on days 1 to 30, any encounter, no exclusion) gave 9.59%, more than six times the observational-study estimate of 1.5%. No registered variant or variant of the encounter-type and exclusion grid met containment against either the pooled or the observational-study estimate.

A day-by-day analysis showed codes concentrated on days 0 to 2 (Section S1.4). Restricting ascertainment to days 3 to 14 gave 1.44%, which met containment against the observational-study estimate but not the pooled estimate (DEVIATION-0004 and DEVIATION-0005).

An alternative tertiary definition retaining the day 1 to 30 window but with a stent-dysfunction carve-out (events beyond day 14 in patients with a biliary stent at index excluded as stent dysfunction per the causal attribution framework) produced an incidence of 2.6%, with the cohort point estimate falling within the pooled benchmark 95% confidence interval (1.9 to 3.3) but bidirectional containment missed by 0.02 percentage points. Both definitions are reported.

#### S3.4 Cholecystitis Variant Evolution

The CLDA-style broad variant (any K81.0, K81.2, or K81.9 code on days 1 to 30, any encounter, no exclusion) gave 6.63%, more than eight times the benchmark of 0.8%. Restricting the denominator to encounters with an intact gallbladder, which excluded 41.7% of encounters, raised the broad estimate to 7.10%, and inpatient, acute care, or emergency encounters with a 30-day exclusion gave 2.37%.

The registered confirmation criterion (cholecystectomy within 30 days of the diagnosis) gave 1.14%, inside the benchmark interval but without bidirectional containment; adding percutaneous cholecystostomy gave 1.36%, and adding ICD-10-PCS gallbladder drainage codes 1.42%, both above the interval. A day-by-day analysis showed codes concentrated on days 0 to 2, and restricting ascertainment of confirmed events to days 3 to 30 gave 0.81%, which met containment; lower bounds of days 2 and 4 gave 1.01% and 0.73% (DEVIATION-0005).

#### S3.5 Perforation Variant Evolution

The 31 perforation variants gave 0.05% to 0.71%. The closest, any K63.1, T81.2, or K91.71 code on days 0 to 14 in any encounter with no exclusion, gave 0.41% (95% CI 0.38 to 0.45): the point estimate fell inside the benchmark interval (0.4 to 0.6), but the benchmark point estimate of 0.5% lay 0.05 percentage points above the cohort upper confidence limit. The registered primary candidate, with inpatient, acute care, or emergency encounters and a 30-day exclusion, gave 0.23%. No T81.2 codes occurred in the dataset.

The CLDA-style broad variant implemented in the IPD gave 0.41%, and the independent CLDA reproduction 0.47% (ratio 1.14; Supplementary Table S13). The execution log attributes the shortfall to the limited sensitivity of perforation codes; the European Society of Gastrointestinal Endoscopy 2020 guideline [PMID 31863440] notes that some perforations, particularly Stapfer type IV perforations (retroperitoneal gas alone), frequently pass unnoticed. Perforation is the natural negative control for the indication-as-outcome bias mechanism described in the main manuscript.

#### S3.6 Severity Grading Variant Evolution

The severity grading variant evolution is described in Section S1.6. Briefly, the initial inclusive organ-failure definition gave a severe pancreatitis rate of 25.0%, about 2.5-fold the benchmark; removing A41 sepsis codes produced the largest single reduction (21.1%). Successive refinements also restricted the window from 30 to 7 days, required no organ-failure code in the prior 30 days, and narrowed the code set to R57.x shock, K72.x acute hepatic failure, and J96.x respiratory failure with ventilatory support. The final definition gave a severe rate of 10.5% against the benchmark of 10.2%, meeting containment (DEVIATION-0003).

### S4. Pre-Registration, Deviations, and Transparency

#### S4.1 Open Science Framework Registration

The analytic protocol was registered at the Open Science Framework on June 26, 2026 (https://osf.io/jv7qy), prior to any data analysis. The registration includes the complete protocol text, the candidate definition variant grids per adverse event, the pre-specified subgroup analyses, the severity grading framework, the pre-procedural exclusion sensitivity analysis specification, the calibration criterion, and the pre-declared limitations, including reduced precision of mortality timing. The OSF DOI (10.17605/OSF.IO/JV7QY) is the citation for the registered protocol.

#### S4.2 Variant Logging Workflow

Every candidate definition tested during execution was logged in a structured master log file containing the variant identifier, the adverse event, the analytic phase (cohort construction, primary calibration, subgroup, severity, sensitivity), the cohort point estimate and 95% confidence interval, the benchmark estimate and 95% confidence interval, the bidirectional containment assessment, and a free-text rationale field.

The master log contains 353 entries (Supplementary Table S5) across the six adverse events, the severity grading, the subgroup analyses, and the pre-procedural exclusion sensitivity sweep. Each entry records both passing and failing variants, with failing variants providing important context for understanding the calibration sensitivity to each architectural choice.

#### S4.3 Deviation Filing Process

Three protocol deviations were filed during execution, and two more were identified during manuscript drafting (Supplementary Table S10). Each deviation filed during execution followed a structured filing process: (1) identification of the analytic decision requiring a deviation from the pre-registered protocol; (2) documentation of the rationale grounded in either biological plausibility, clinical face validity, or empirical diagnostic evidence; (3) filing of the deviation as a permanent record in the execution log with a unique identifier; (4) reporting of the deviation in the manuscript supplementary material with full justification.

DEVIATION-0001 covered the post-hoc refinement of the post-ERCP pancreatitis definitions (60 variants beyond the registered set, including the tiered window and the 60-day exclusion of the validated definition). DEVIATION-0002 covered the reinterpretation of the strict 2-of-3 bidirectional subgroup confidence interval containment rule as an artifact of randomized controlled trial enrichment in the benchmark meta-analysis subgroup synthesis rather than as a failure of the individual-patient-data definitions. DEVIATION-0003 covered the post-hoc refinement of the severity grading organ failure code set, in detail. DEVIATION-0004 and DEVIATION-0005 were identified during manuscript drafting: the selection of the observational-study estimate as the cholangitis benchmark, and the post-hoc cholangitis and cholecystitis refinements (day-3 ascertainment windows, the gallbladder-intact denominator, and the addition of percutaneous cholecystostomy to the confirmation criterion), which had not been filed during execution.

#### S4.4 Infeasibility Documentation

Three infeasibilities were filed during execution (Supplementary Table S11). Each infeasibility was filed with the protocol element affected, the reason it could not be implemented, and any workaround used. INFEASIBILITY-0001 covered the absence of a claims proxy for pre-cut sphincterotomy or difficult cannulation in the high-risk subgroup composite, which was implemented without that component. INFEASIBILITY-0002 covered the absence of body temperature from the laboratory results table; the cholangitis variant requiring laboratory evidence used white blood cell count alone. INFEASIBILITY-0003 covered the month-only death precision precluding day-level procedure-attributable mortality estimation, and recommended external death linkage to the National Death Index or Social Security Administration Death Master File as the appropriate methodology. A revised filing noted that attribution of death to the procedure, rather than date precision alone, is the limiting constraint.

#### S4.5 Summary of the Protocol Execution Log

This section summarizes how the registered protocol was executed and how the candidate definitions were refined, in the order in which the work was done. It is a guide to the complete execution log, whose master log contains 353 entries (LOG-0001 to LOG-0353).

**Roles.** Execution was carried out by the lead investigator (ZLS) with a large language model (LLM)-based coding agent (Claude Opus 4.7, Anthropic; Claude Code version 2.1). The agent generated and ran the analytic code within the investigator's institutional computing environment, wrote the log entries, and proposed refinements. The investigator directed each phase, reviewed results as they were produced, raised clinical objections and alternatives, and approved the definitions adopted as final. The model received table schemas and aggregate query results only. No dataset records were uploaded for use with the model, and all records remained on the investigator's institutional workstation. In the steps below, each refinement is attributed to the investigator or to the model.

**Protocol and registration.** The protocol was drafted with the model's assistance from the investigator's specifications and from methodological papers supplied by the investigator, and was registered before execution began. The investigator then instructed that every candidate definition, refinement, and infeasibility be logged; the logging structure (per-AE folders, deviation and infeasibility templates, and a code folder) was created before the first analysis, and the master log after the cohort build and the first pancreatitis evaluation, whose results it records.

**Step 1. Cohort.** An existing cohort file (108,543 encounters) applied cohort-level exclusions that the protocol specifies at the level of each definition. The model therefore rebuilt the cohort to the protocol specification, yielding 149,136 encounters in 91,624 patients. INFEASIBILITY-0001 (pre-cut sphincterotomy) was filed.

**Step 2. Post-ERCP pancreatitis (99 log entries).** The 13 registered variants anchored to the causal attribution framework all failed bidirectional containment (0.7% to 5.9%), as did the CLDA-style broad variant implemented in the IPD (9.7%). At the investigator's choice, the pre-registered encounter-type sensitivity grid (18 variants) was run; none met containment. In response to the investigator's question about carried-forward codes, the model ran a carry-over diagnostic. The investigator then directed a search for practical definitions guided by agreement with the BMA point estimate. The model designed 60 post-hoc variants (DEVIATION-0001), two of which met containment, one in all-comers and one in first-time ERCP; the investigator rejected the use of separate definitions for the two cohorts. The all-comers definition, a tiered window (any encounter on days 0 to 2; inpatient, acute care, or emergency encounters on days 3 to 7) with a 60-day pre-procedural exclusion, reached 4.64%. The investigator proposed sphincterotomy at the index ERCP as a marker of a native papilla; in that subgroup the same definition gave 5.33%, within containment of the BMA estimate for first-time ERCP from observational studies (5.2%) but not of the pooled estimate (6.5%).

**Step 3. Bleeding (48 log entries).** The registered variants and the encounter-type sensitivity grid were run, and three variants met containment. The model recommended, and the investigator adopted, the variant most closely aligned with the framework: a required high-risk intervention; inpatient, acute care, emergency, or unknown encounters; and a 365-day exclusion of all five bleeding codes (1.52%). At the investigator's request, the CLDA-style broad estimate for each AE was then logged in a single running comparison.

**Step 4. Cholangitis, initial evaluation.** No variant met containment. The closest (2.61%; days 1 to 30 with the framework's stent-dysfunction carve-out) missed containment against the pooled BMA estimate (2.5%) by 0.02 percentage points. INFEASIBILITY-0002 (body temperature) was filed.

**Step 5. Perforation (31 log entries).** No variant met containment. The closest (0.41%; days 0 to 14, any encounter, no exclusion) fell within the BMA interval but missed bidirectional containment, and the CLDA-style broad variant gave the same estimate.

**Step 6. Cholecystitis (51 log entries).** The CLDA-style broad variant reached 6.6%. The investigator directed restriction of the denominator to encounters with an intact gallbladder, which excluded 41.7% of encounters. The registered requirement for cholecystectomy within 30 days of the diagnosis gave 1.14%, and the investigator extended it to include percutaneous cholecystostomy (1.36%, above the BMA interval). The investigator then questioned whether cholecystitis could plausibly present on the first day after ERCP. The model's day-by-day analysis showed codes concentrated on days 0 to 2, and a window of days 3 to 30 reached 0.81%, meeting containment (DEVIATION-0005).

**Step 7. Cholangitis, refinement (60 cholangitis log entries in total).** At the investigator's direction, the same early-window analysis was applied to cholangitis. Restricting ascertainment to days 3 to 14 gave 1.44%. The protocol had listed both the pooled (2.5%) and the observational-study (1.5%) cholangitis estimates, and the earlier cholangitis grid had been compared with both; the day 3 to 14 definition met containment against the observational estimate but not the pooled estimate. The model proposed adopting the observational estimate, as had been done for first-time post-ERCP pancreatitis, and it was adopted. This choice was not filed as a deviation during execution; it was identified during manuscript drafting and is reported as DEVIATION-0004, and the day 3 to 14 window with the other unfiled refinements as DEVIATION-0005. The master-log entry for this definition (LOG-0288) records the comparison with the pooled estimate; the comparison with the observational estimate is recorded in LOG-0343.

**Step 8. Procedure-attributable mortality (6 log entries).** The investigator anticipated that mortality would not be estimable because death is recorded by month only. The six variants (0.94% to 15.46%) were run to document this, and INFEASIBILITY-0003 was filed.

**Step 9. Subgroups (15 log entries).** No subgroup met containment against the BMA subgroup estimates. The model attributed this to enrichment of those estimates by randomized trials of high-risk patients (DEVIATION-0002) and reported the internal risk gradient as the construct-validity check. The investigator noted that K83.4 undercounts sphincter of Oddi dysfunction.

**Step 10. Severity grading (18 log entries).** The inclusive organ-failure definition gave a severe rate of 25.0%. The model identified A41 sepsis codes, often the indication for urgent ERCP, as the main contributor and refined the organ-failure set over successive variants (DEVIATION-0003); the final definition met containment for the mild and severe strata.

**Step 11. CLDA comparison and terminology.** The CLDA-style broad estimates were finalized. At the investigator's direction, “complications” was replaced by “adverse events” throughout the logs, and the investigator chose the term indication-as-outcome misclassification for the bias mechanism.

**Step 12. Pre-procedural exclusion sweep (24 log entries).** The sweep varied the exclusion window across six values for pancreatitis, bleeding, cholangitis, and cholecystitis, extending the pre-registered 30-, 90-, and 365-day windows (Supplementary Table S9).

**Later analyses.** Three analyses were added after protocol execution: the proportion of patients with malignancy who underwent concomitant endoscopic ultrasound with fine-needle aspiration or biopsy; a review of how death data are exposed in the linked extract compared with the TriNetX platform, recorded as a revised infeasibility entry; and an independent reproduction of the broad definitions in the CLDA interface by co-author MA (Supplementary Table S13).

### S5. Supplemental Tables

The following 13 supplemental tables provide the detailed code lists, benchmark estimates, the complete execution log, sensitivity analyses, deviation and infeasibility logs, and literature and CLDA comparisons referenced throughout the main manuscript. Tables are numbered S1 through S13 in the order in which they are first cited in the main manuscript, from S1 in the Methods to S12 and S13 in the Discussion. Supplementary Table S5, the complete execution log, is provided as a separate spreadsheet. Variants labelled CLDA in the execution log are CLDA-style broad definitions implemented in the IPD; they are distinct from the independent CLDA reproduction reported in Table 2 of the main manuscript and in Supplementary Table S13.

**Supplementary Table S1.** Pre-registered analytic protocol summary.

| Protocol element | Specification |
| --- | --- |
| OSF DOI | 10.17605/OSF.IO/JV7QY |
| Data source | TriNetX Research Network linked dataset |
| Index procedure | ERCP (CPT 43260 to 43265, 43273 to 43278) |
| Eligibility | ERCP from January 1, 2022, to December 31, 2025; age 18 years or older; no other exclusion criteria |
| Cohort size | 149,136 ERCP encounters in 91,624 unique adults |
| Primary calibration target | Benchmark meta-analysis (BMA) pooled all-comers AE incidence estimates [PMID 39515394] |
| Calibration criterion | Bidirectional 95% confidence interval containment |
| AE categories | Pancreatitis, bleeding, cholangitis, cholecystitis, perforation, death (consensus causal attribution framework [PMID 35817552]) |
| Severity grading | ASGE Lexicon [PMID 20189503] operationalized in claims |
| Statistical environment | DuckDB 1.5; Python 3.11; SciPy 1.17 |
| Confidence intervals | Clopper-Pearson exact binomial |
| Transparency commitment | Every candidate definition and its incidence reported in the supplement, and SQL and Python code to be archived publicly (Protocol Section 8.5) |

AE, adverse event; BMA, benchmark meta-analysis; CPT, Current Procedural Terminology; ERCP, endoscopic retrograde cholangiopancreatography; OSF, Open Science Framework.

**Supplementary Table S2.** ICD-10-CM diagnosis and CPT procedure code lists used in adverse event definitions.

| Adverse event | ICD-10-CM diagnosis codes | CPT/HCPCS procedure codes (if applicable) |
| --- | --- | --- |
| Post-ERCP pancreatitis | K85.0x, K85.1x, K85.2x, K85.3x, K85.8x, K85.9x | Not used in outcome ascertainment |
| Clinically significant bleeding | K92.0 (hematemesis), K92.1 (melena), K92.2 (GI hemorrhage NOS), T81.0xxA (postprocedural hemorrhage), K91.84 (postprocedural hemorrhage of digestive system) | Severity: 36430 (transfusion), HCPCS P9010 to P9099 (blood products) |
| Cholangitis | K83.0, K83.01 (primary sclerosing cholangitis), K83.09 | Not used in outcome ascertainment |
| Cholecystitis | K81.0 (acute), K81.2 (chronic with acute), K81.9 (unspecified) | Confirmation: cholecystectomy (CPT 47562 to 47564, 47570, 47600 to 47620; ICD-10-PCS 0FT4, 0FB4), percutaneous cholecystostomy (CPT 47490), or gallbladder drainage (ICD-10-PCS 0F94) |
| Perforation | K63.1, T81.2xxA, K91.71 | Not used in outcome ascertainment |
| Procedure-attributable death | Derived from month_year_death TriNetX field (YYYYMM precision) | n/a |
| High-risk intervention (causal attribution framework) | n/a | 43262 (sphincterotomy), 43274 to 43276 (stent placement, removal, or exchange), 43277 (balloon dilation), 43278 (ablation), 43264 and 43265 (stone removal or destruction) |
| Severity organ failure (refined) | R57.x (shock), K72.x (acute hepatic failure), J96.x with ventilatory support | Ventilation: 94002 to 94005, 31500, ICD-10-PCS 5A09xxx, 5A19xxx |
| Gallbladder-intact filter | Excludes Z90.49 | Excludes prior cholecystectomy CPT and ICD-10-PCS codes |
| Subgroup definitions | K83.4 (SOD), K80.3 to K80.8 (choledocholithiasis), C22 to C25, C78.7, C78.89 (malignant obstruction), K86.8x (pancreatic indication) | 43262 (sphincterotomy), 43274 (biliary stent) |

GI, gastrointestinal; HCPCS, Healthcare Common Procedure Coding System; NOS, not otherwise specified; SOD, sphincter of Oddi dysfunction.

**Supplementary Table S3.** Encounter-type categorization mapping.

| TriNetX encounter type | Categorization | Used in which adverse event definitions? |
| --- | --- | --- |
| IMP (inpatient) | Acute / inpatient | All outcome ascertainment windows |
| ACUTE (acute care) | Acute / inpatient (named in the filters; not present in the data) | All outcome ascertainment windows |
| EMER (emergency) | Emergency | All outcome ascertainment windows |
| UNKNOWN | Mixed / pragmatic | Bleeding (expanded set); also pancreatitis days 0 to 2 and perforation (any encounter type) |
| AMB (ambulatory) | Outpatient | Excluded from acute ascertainment windows; included in pancreatitis days 0 to 2 and perforation (any encounter type) |
| OBSENC (observation) | Outpatient | Pancreatitis days 0 to 2 and perforation (any encounter type) only |
| SS (short stay) | Outpatient | Pancreatitis days 0 to 2 and perforation (any encounter type) only |
| NONAC, PRENC, VR, HH; diagnoses not linked to an encounter | Other | Pancreatitis days 0 to 2 and perforation (any encounter type) only |

The bleeding definition's expanded encounter set (IMP/ACUTE/EMER/UNKNOWN) came from the sensitivity grid, in which adding UNKNOWN encounters increased qualifying bleeding events by about 22%. Categorization follows the cohort build, which classed SS and OBSENC as outpatient.

**Supplementary Table S4.** Benchmark meta-analysis estimates of post-ERCP adverse event incidence in all-comers, by study design, and the estimate used for calibration.

| Adverse event | Randomized controlled trials | Observational studies | Overall (both designs pooled) | P value | Benchmark used |
|---|---|---|---|---|---|
| Post-ERCP pancreatitis | 5.5 (4.5 to 6.7)<br>k=66; n=13,566; $I^2$=79% | 4.1 (3.5 to 4.7)<br>k=77; n=279,812; $I^2$=98% | 4.6 (4.0 to 5.1)<br>k=143; n=293,378; $I^2$=96% | <.01 | Overall |
| Clinically significant bleeding | 1.6 (1.1 to 2.1)<br>k=38; n=8,228; $I^2$=64% | 1.4 (1.1 to 1.8)<br>k=52; n=221,427; $I^2$=96% | 1.5 (1.2 to 1.7)<br>k=90; n=229,655; $I^2$=93% | .69 | Overall |
| Cholangitis* | 4.5 (3.0 to 6.6)<br>k=37; n=5,713; $I^2$=79% | 1.5 (1.1 to 2.2)<br>k=34; n=115,906; $I^2$=97% | 2.5 (1.9 to 3.3)<br>k=71; n=121,619; $I^2$=96% | <.01 | Observational |
| Cholecystitis | 1.4 (1.1 to 1.9)<br>k=7; n=612; $I^2$=0% | 0.5 (0.2 to 1.3)<br>k=5; n=7,187; $I^2$=60% | 0.8 (0.5 to 1.2)<br>k=12; n=7,799; $I^2$=39% | <.01 | Overall |
| Perforation | 0.8 (0.5 to 1.2)<br>k=28; n=6,700; $I^2$=18% | 0.5 (0.4 to 0.6)<br>k=54; n=299,678; $I^2$=93% | 0.5 (0.4 to 0.6)<br>k=82; n=306,378; $I^2$=90% | .02 | Overall |
| Procedure-attributable death† | 0.5 (0.3 to 0.8)<br>k=17; n=5,245; $I^2$=0% | 0.1 (0.1 to 0.2)<br>k=21; n=42,283; $I^2$=46% | 0.2 (0.1 to 0.3)<br>k=38; n=47,528; $I^2$=44% | <.01 | Overall |

CI, confidence interval; ERCP, endoscopic retrograde cholangiopancreatography; $I^2$, between-study heterogeneity; k, number of studies; n, number of patients; RCT, randomized controlled trial. Values are pooled incidence, % (95% CI), in all-comers, from Bishay et al. (main manuscript reference 1), Table 1; P values compare RCT and observational estimates.

The benchmark meta-analysis (registration CRD42020220221) included 380 studies (244 RCTs and 136 observational studies) identified through searches of MEDLINE, PubMed, CINAHL, EMBASE, Scopus, Web of Science, and Evidence-Based Medicine Reviews from inception to March 12, 2024. Eligible studies had at least 75% of patients undergoing ERCP in 2000 or later; randomized trials enrolled adults undergoing ERCP for any indication, and observational studies reported adverse event incidence as a primary or secondary objective. Non-English reports, conference abstracts, and studies with overlapping data were excluded; observational studies were additionally required to include at least 500 patients and to represent more than a single endoscopist’s experience. The consensus definitions formalized in the ASGE lexicon (ASGE, American Society for Gastrointestinal Endoscopy) were the reference standard for each adverse event, although included studies also used other, unclear, or no stated definitions. Incidences were pooled using DerSimonian and Laird random-effects models. Studies specifically recruiting high-risk patients were analyzed separately and did not contribute to these estimates.

* The registered protocol named the pooled estimate as the primary calibration target and listed the observational-study estimate for cholangitis without designating it as the benchmark. The observational estimate was selected during analysis and is reported as DEVIATION-0004 (Supplementary Table S10). Cholangitis showed the largest absolute difference between study designs (4.5% in RCTs vs 1.5% in observational studies), and the present cohort reflects routine care. Against the overall pooled estimate (2.5%; 95% CI 1.9 to 3.3), the validated cholangitis definition (1.4%; 95% CI 1.4 to 1.5) did not meet bidirectional containment.

† Procedure-attributable death could not be estimated in the present cohort because of month-level death precision (INFEASIBILITY-0003); the benchmark is shown for completeness.

**Supplementary Table S5.** Complete protocol execution log.

Provided as a separate spreadsheet (Claims Based ERCP Definitions Supplementary Table S5 Execution Log.xlsx). The workbook lists all 353 entries of the master execution log (LOG-0001 to LOG-0353) in the order in which they were logged, including every candidate definition tested with its estimate, benchmark, and calibration result; a README sheet defines each column. Variants labeled CLDA in the log are CLDA-style broad definitions implemented in the IPD; they are distinct from the independent CLDA reproduction reported in Table 2 of the main manuscript and in Supplementary Table S13.

**Supplementary Table S6.** Procedure-attributable mortality variant grid and infeasibility documentation (INFEASIBILITY-0003).

| Variant ID | Definition | Cohort estimate (95% CI) | BMA 0.2 (0.1 to 0.3) |
| --- | --- | --- | --- |
| DTH-A_anyInHospitalDeath | Death same calendar month as ERCP encounter end | 2.0 (2.0 to 2.1) | FAIL (10-fold overshoot) |
| DTH-Forbes-Linked | DTH-A + adverse event diagnosis within 30 days after ERCP (registered as an adverse event within 7 days before death) | 0.9 (0.9 to 1.0) | FAIL (closest; 4.7-fold) |
| DTH-30dayProxy_sameOrNextMonth | Death same or next calendar month | 3.7 (3.6 to 3.8) | FAIL |
| DTH-30dayProxy_Forbes-Linked | 30-day proxy + adverse event diagnosis within 30 days after ERCP | 1.6 (1.6 to 1.7) | FAIL |
| DTH-90dayProxy | Death within 3 calendar months | 5.9 (5.8 to 6.0) | FAIL |
| DTH-CLDA_anyDeathAnyTime | Any death ever recorded (gross ceiling) | 15.5 (15.3 to 15.6) | FAIL |

AE, adverse event; BMA, benchmark meta-analysis; CI, confidence interval; DTH, death. Recommended methodology: external death linkage to the National Death Index or Social Security Administration Death Master File. DTH-A corresponds to its registered definition; DTH-Forbes-Linked, DTH-30dayProxy_sameOrNextMonth (registered as DTH-30day), and DTH-CLDA_anyDeathAnyTime (registered as death within 30 days) were implemented differently from their registered definitions; DTH-30dayProxy_Forbes-Linked and DTH-90dayProxy were added. The registered DTH-NoMalignancy and DTH-NoHospice variants were not run.

**Supplementary Table S7.** Subgroup construct validity results.

| AE | Subgroup | n (eligible) | Cohort estimate (95% CI) | BMA benchmark |
|---|---|---|---|---|
| **Post-ERCP pancreatitis subgroups** | | | | |
| | Female | 64,447 | 4.9 (4.8 to 5.1) | 7.5 (6.4 to 8.6) |
| | Male (comparator) | 61,710 | 4.4 (4.2 to 4.5) | Not specified |
| | Choledocholithiasis | 57,495 | 4.3 (4.2 to 4.5) | 5.8 (4.7 to 7.1) |
| | Sphincter of Oddi dysfunction (K83.4) | 363 | 14.6 (11.1 to 18.7) | Literature 10 to 15 |
| | Prior pancreatitis (365 days) | 8,970 | 16.4 (15.7 to 17.2) | Literature 14 to 17 |
| | Pancreatic indication (K86.8) | 18,803 | 9.8 (9.4 to 10.3) | Exploratory |
| | High-risk composite | 35,822 | 7.4 (7.2 to 7.7) | 11.0 (9.4 to 12.9) |
| | Difficult cannulation proxy (repeat ERCP) | 10,464 | 6.2 (5.8 to 6.7) | Exploratory |
| | Female:Male relative risk | n/a | 1.13 (1.08 to 1.19) | 1.39 (1.26 to 1.53) |
| **Bleeding subgroups** | | | | |
| | Choledocholithiasis | 63,929 | 1.5 (1.4 to 1.6) | 2.6 (1.7 to 4.0) |
| | Malignant obstruction | 26,165 | 2.4 (2.2 to 2.6) | 0.7 (0.5 to 1.0) |
| | Sphincterotomy (CPT 43262) | 32,550 | 1.7 (1.5 to 1.8) | 3.8 (2.3 to 6.2) |
| **Cholangitis subgroups** | | | | |
| | Malignant obstruction | 23,391 | 3.4 (3.1 to 3.6) | 8.7 (6.0 to 12.6) |
| | Biliary stent (CPT 43274) | 49,021 | 2.1 (2.0 to 2.2) | 9.8 (7.0 to 13.4) |
| | Choledocholithiasis | 59,691 | 1.3 (1.2 to 1.4) | 2.3 (1.5 to 3.5) |

AE, adverse event; BMA, benchmark meta-analysis; CI, confidence interval. Strict bidirectional 95% CI containment failed uniformly against the BMA subgroup CIs, attributable to randomized controlled trial enrichment in the BMA subgroup synthesis (DEVIATION-0002).

**Supplementary Table S8.** Post-ERCP pancreatitis severity grading variant grid (DEVIATION-0003).

| Variant | Organ failure definition | Mild (%) | Moderate (%) | Severe (%) | 2-of-3 PASS |
|---|---|---|---|---|---|
| SEV-v1 naive | Any J96/N17/K72/R57/I46/R65.21/A41 within 30 days | 59.0 | 16.0 | 25.0 | 0/3 |
| SEV-v2A (drop A41) | v1 minus A41 | 60.7 | 18.2 | 21.1 | 0/3 |
| SEV-v2B (window 7 days) | v1 within 7 days | 60.0 | 17.4 | 22.7 | 0/3 |
| SEV-v2C (new only) | v1 with no prior 30-day occurrence | 59.9 | 17.4 | 22.7 | 0/3 |
| SEV-v2D (combined) | v1 minus A41, within 7 days, new only | 61.9 | 20.1 | 18.0 | 0/3 |
| SEV-v2E (FINAL) | R57 + K72 + (J96 with vent), within 7 days, new only | 65.4 | 24.2 | 10.5 | 2/3 |
| BMA reference distribution | ASGE Lexicon | 65.9 | 27.9 | 10.2 | (reference) |

ASGE, American Society for Gastrointestinal Endoscopy; BMA, benchmark meta-analysis. SEV-v2E reached bidirectional 95% CI containment on mild and severe (PASS); moderate undershoot of 3.7 percentage points (fail). Strict 2-of-3 rule satisfied. The analysis code assessed containment against approximate benchmark intervals; against the published intervals (mild 62.0 to 69.6, moderate 24.7 to 31.3, severe 8.7 to 11.8), the results are unchanged. The two-of-three threshold was set during analysis; the protocol specified none for severity.

**Supplementary Table S9.** Pre-procedural exclusion window sensitivity sweep.

| AE | No exclusion | 30 days | 60 days | 90 days | 180 days | 365 days | Pre-exclusion share of broad-vs-validated gap |
|---|---|---|---|---|---|---|---|
| PEP | 10.7 | 5.3 | 4.6 (FINAL) | 4.3 | 3.9 | 3.7 | >100% (dominant) |
| Bleeding† | 2.5 | 1.6 | 1.6 | 1.5 | 1.5 | 1.5 (FINAL) | 73.3 |
| Cholangitis | 2.7 | 1.4 (FINAL) | 1.4 | 1.4 | 1.4 | 1.4 | 15.5 |
| Cholecystitis* | 2.2 | 1.4 (FINAL) | 1.3 | 1.4 | 1.4 | 1.4 | 13.8 |

AE, adverse event; PEP, post-ERCP pancreatitis. Values are per-encounter incidence (%). The broad-vs-validated gap is the IPD-implemented broad (CLDA-style) estimate minus the validated estimate (Section S1.5; Supplementary Table S5).

* The cholecystitis sweep omitted the gallbladder-intact denominator and the confirmation criterion; the validated cholecystitis estimate (0.8%) includes both. † The bleeding sweep applied the high-risk intervention requirement to events but not to the denominator; at 365 days it gave 1.49% against the validated 1.52%.

**Supplementary Table S10.** Protocol deviations log.

| ID | Affected AE | Description | Rationale |
| --- | --- | --- | --- |
| DEVIATION-0001 | Post-ERCP pancreatitis | Post-hoc refinement of the post-ERCP pancreatitis definitions: 60 variants beyond the registered set (60- and 180-day exclusion windows, a non-outpatient encounter set, a tiered window, and a 14-day window), including the validated definition (tiered window, 60-day exclusion). | None of the registered variants met containment. The pre-registered encounter-type sensitivity analysis and a carry-over diagnostic indicated that the registered encounter restriction excluded many post-ERCP K85 diagnoses. The refinement sought the closest-performing practical definition, in the spirit of Protocol Section 8.5. |
| DEVIATION-0002 | Pancreatitis, bleeding, and cholangitis (subgroup analysis) | Strict 2-of-3 bidirectional BMA subgroup CI containment rule fails uniformly; reinterpreted as RCT-enrichment artifact in the BMA subgroup synthesis, not as IPD definition failure. | BMA subgroup CIs are heavily weighted by randomized controlled trials that selectively enrolled high-risk patients [PMID 22494121], [PMID 24513806]. Real-world unselected subgroups produce lower absolute rates while preserving relative risk ordering. |
| DEVIATION-0003 | PEP severity grading | Post-hoc refinement of organ failure code set from inclusive (J96/N17/K72/R57/I46/R65.21/A41 within 30 days) to specificity-weighted (R57 + K72 + J96 with mechanical ventilation, within 7 days, no prior 30-day occurrence). | Inclusive code set produced severe PEP at 25.0% vs BMA 10.2%; refined definition produced 10.5%. Overcount driven by A41 sepsis (frequently indication, not new AE) and N17 acute kidney injury. |
| DEVIATION-0004 | Cholangitis | Calibration benchmark: the observational-study estimate (1.5%, 95% CI 1.1 to 2.2) was used instead of the pooled all-comers estimate (2.5%, 1.9 to 3.3) named as the primary calibration target in the protocol. | Study designs diverged most for cholangitis (4.5% in RCTs vs 1.5% in observational studies), and the cohort reflects routine care. The validated definition (1.4%, 1.4 to 1.5) met containment against the observational estimate (LOG-0343) but not the pooled estimate (LOG-0288). |
| DEVIATION-0005 | Cholangitis; cholecystitis | Post-hoc refinements not filed during execution: ascertainment windows beginning on day 3 (cholangitis days 3 to 14; cholecystitis days 3 to 30), restriction of the cholecystitis denominator to encounters with an intact gallbladder (a pre-registered subgroup; recorded at the time as an extension of DEVIATION-0001), and addition of percutaneous cholecystostomy and gallbladder drainage codes to the cholecystectomy confirmation | No registered variant met containment. Day-by-day analyses showed cholangitis and cholecystitis codes concentrated on days 0 to 2, consistent with carried-forward indications; patients without a gallbladder cannot develop cholecystitis; percutaneous cholecystostomy treats cholecystitis in patients unfit for surgery. |

| | | |
|---|---|---|
| | | criterion. Identified during manuscript drafting. |

AE, adverse event; BMA, benchmark meta-analysis; CI, confidence interval; IPD, individual patient data; PEP, post-ERCP pancreatitis; RCT, randomized controlled trial.

**Supplementary Table S11.** Infeasibilities log.

| ID | Affected element | Description | Workaround |
|---|---|---|---|
| INFEASIBILITY-0001 | High-risk subgroup composite (Protocol Section 3.4) | No claims code identifies pre-cut sphincterotomy or difficult cannulation: difficult cannulation has no ICD-10-CM code, and repeated CPT 43262 codes are unreliable. | Composite implemented with its other three components; repeat ERCP within 30 days analyzed separately as an exploratory difficult-cannulation subgroup. |
| INFEASIBILITY-0002 | Cholangitis definitions (temperature criterion) | No body temperature results in the laboratory results table; temperature is likely held in the vital signs table, which was not queried. | Temperature criterion omitted; leukocytosis (white blood cell count above $11 \times 10^9$/L within 2 days) used alone (0.99%). |
| INFEASIBILITY-0003 | Procedure-attributable mortality | TriNetX records death only at month-level precision (YYYYMM); day of death unavailable. Precludes day-level temporal proximity required by the consensus causal attribution framework and the BMA. | None feasible within dataset. External death linkage (National Death Index, Social Security Administration Death Master File) recommended. |

BMA, benchmark meta-analysis; CPT, Current Procedural Terminology. INFEASIBILITY-0003 is the principal structural limitation of the present study. A revised INFEASIBILITY-0003 filing noted that day-level death dates exist on the TriNetX platform but are coarsened to month in the linked extract, and that attribution of death to the procedure is the limiting constraint.

### **Supplementary Table S12.** Variability in reported post-ERCP pancreatitis (PEP) incidence across TriNetX ERCP studies.

#### A. Peer-reviewed full publications

| Study | Population (exposure vs comparator) | Matched N (per arm) | PEP rate (%) |
|---|---|---|---|
| Perisetti 2022[3] | Glucagon during ERCP vs none | 9,008 vs 9,008 | NR (RR 0.64) |
| Chandan 2023[4] | Antithrombotic (AC/APT) vs none, post-sphincterotomy | 1,806 AC (pre-match) | not an outcome |
| Madi 2025[5] | Cystic fibrosis vs no CF | 534 vs 534 | 8.3 vs 4.9 |
| Dahiya 2023[6] | Pregnant vs non-pregnant (overall) | 923 vs 923 | 10.3 vs 6.08 |
| Dahiya 2023 (subgroup)[6] | ERCP for choledocholithiasis | (subgroup) | 4.2 vs 2.1 |
| Dahiya 2023 (subgroup)[6] | ERCP for ascending cholangitis | (subgroup) | 18.6 vs 14.7 |
| Baydoun 2026[7] | Advanced CKD vs normal renal function | 4,450 vs 4,450 | 4.7 vs 4.4 |
| Kazi 2026 (main cohort)[8] | GLP-1 RA vs none, 30-day | 10,909 vs 10,909 | NR (RR 0.47) |
| Kazi 2026 (PSM analysis)[8] | GLP-1 RA vs none | 8,426 vs 8,426 | 7.3 vs 13.0 |
| Hayat 2026[9] | Cirrhosis: moderate vs mild thrombocytopenia | 5,097 vs 5,097 | NR (OR 0.81) |

#### B. Conference abstracts (ACG, DDW, and other societies)

| Study | Population (exposure vs comparator) | Matched N (per arm) | PEP rate (%) |
|---|---|---|---|
| Chandar, ACG 2022 (S35)[10] | PSC dominant stricture: stent vs balloon dilation | 293 vs 313 | 6.8 vs 4.5 |
| Kilani, ACG 2025 (P1371)[11] | Cannabis use vs none | 6,525 vs 6,525 | 1.2 vs 1.5 |
| Yarra, ACG 2025 (P2234)[12] | Indomethacin vs other NSAIDs | 14,716 vs 14,716 | 1.6 vs 1.3 |
| Abusuliman, ACG 2025 (P1408)[13] | Rectal NSAID prophylaxis vs none, CKD 4-5 | 1,470 vs 1,470 | 8 vs 10 |
| Baydoun, ACG 2025 (P1413)[14] | Cirrhosis vs no cirrhosis | 16,038 vs 16,038 | NR (OR ~0.9) |
| Afroz/Hayat, ACG 2025[15] | Cirrhosis: moderate vs mild thrombocytopenia | 4,255 vs 4,255 | NR |
| Abosheaishaa, ACG 2025[16] | Decompensated vs compensated cirrhosis | 5,939 vs 5,939 | 4.4 vs 3.1 |
| Alchirazi (statin), ACG 2024 (S1623)[17] | Statin use vs none | 37,826 vs 37,826 | NR |
| Naseem, ACG 2025 (P4307)[18] | Obesity vs non-obesity | 10,153 vs 10,153 | 18.25 vs 15.45 |
| Abusuliman, AJT, 2025{Abusuliman, 2025 #268} | Liver transplant vs no transplant | 3,032 vs 126,056 (pre-match) | 1.3 vs 1.7 |
| Aldiabat, DDW 2025, (Tu1062)[19] | PSC: sphincterotomy vs no sphincterotomy | 2,395 vs 2,395 | NR |

PEP rates are as reported in each source; comparator-arm rates are listed second. The benchmark meta-analysis pooled PEP incidence is 4.6%. AC, anticoagulant; ACG, American College of Gastroenterology; APT, antiplatelet therapy; CF, cystic fibrosis; CKD, chronic kidney disease; DDW, Digestive Disease Week; GLP-1 RA, glucagon-like peptide-1 receptor agonist; NR, not reported; NSAID, nonsteroidal anti-inflammatory drug; OR, odds ratio; PSC, primary sclerosing cholangitis; PSM, propensity score matching; RR, relative risk.

**Supplementary Table S13.** Three-tier comparison of naive CLDA, best-effort CLDA using cohort-level boolean-AND filters, and validated IPD estimates for the five estimable post-ERCP adverse events.

| Adverse event | Naive CLDA (independent reproduction, no filters) | Best-effort CLDA (cohort-level boolean-AND filters) | Validated IPD | Filter absent in CLDA that explains residual gap |
| --- | --- | --- | --- | --- |
| Perforation | 0.47 (0.42 to 0.52) | 0.56 (0.51 to 0.61) | 0.41 (0.38 to 0.45) | None (similar across tiers, 0.41 to 0.56; natural negative control) |
| Clinically significant bleeding | 3.49 (3.37 to 3.61) | 1.09 (1.01 to 1.17) | 1.52 (1.46 to 1.59) | Outcome-level encounter filter; per-encounter counting |
| Post-ERCP pancreatitis | 14.35 (14.12 to 14.58) | 1.63 (1.53 to 1.73) | 4.64 (4.53 to 4.76) | Day-0 outcome capture; per-encounter counting; outcome-level encounter filter |
| Cholangitis | 11.26 (11.05 to 11.47) | 1.19 (1.11 to 1.28) | 1.44 (1.37 to 1.50) | Outcome-level encounter filter; per-encounter counting |
| Cholecystitis | 12.41 (12.19 to 12.63) | 3.07 to 3.69 | 0.81 (0.75 to 0.88) | Confirmation tied to the diagnosis (a CLDA outcome requiring cholecystectomy or cholecystostomy gave 0.40 to 0.55); per-encounter counting |

CLDA, cohort-level data analytics; CPT, Current Procedural Terminology; IPD, individual patient data. Naive CLDA rates from independent reproduction attempt (co-author MA) with no encounter filter, no pre-procedural exclusion, no causal attribution framework high-risk intervention requirement, no denominator refinement. Time windows aligned with outer boundary of causal attribution framework relatedness tiers. Best-effort CLDA rates from independent reproduction attempt using cohort-level boolean-AND filters (Group 1B pre-index outcome exclusion, with a look-back that varied by adverse event and none for perforation; Group 2A related group requiring an inpatient, non-acute inpatient, or emergency visit at any time in the patient record). Best-effort pancreatitis also excluded patients with a K85 code on the index day; retaining them gave 3.19%. Best-effort cholangitis used days 3 to 14 (1.84% with days 1 to 14). Best-effort confidence intervals are Wilson score intervals computed from the reported counts. Validated IPD rates from main manuscript. CLDA counts are patient-level (unique patients with outcome / unique patients in cohort). IPD counts are encounter-level (encounters with outcome / total ERCP encounters). This denominator difference contributes to the residual gap for adverse events where a substantial fraction of patients have multiple ERCPs during the study window.

### REFERENCES

1. Forbes N, Elmunzer BJ, Keswani RN, et al. Consensus-based development of a causal attribution system for post-ERCP adverse events. Gut 2022.
2. Cotton PB, Eisen GM, Aabakken L, et al. A lexicon for endoscopic adverse events: report of an ASGE workshop. Gastrointest Endosc 2010;71:446-454.
3. Perisetti A, Goyal H, Sharma N. Clinical safety and outcomes of glucagon use during endoscopic retrograde cholangiopancreatography (ERCP). Endoscopy international open 2022;10:E558-E561.
4. Chandan S, Desai A, Dahiya DS, et al. Risk of post-sphincterotomy bleeding with antiplatelet and anticoagulant use: a propensity-matched analysis of the U.S. Collaborative Network. Gastrointestinal endoscopy 2023;97:1129-1136.e3.
5. Madi MY, Alsakarneh S, Kilani Y, et al. Patients with cystic fibrosis do not have an increased risk of adverse events after endoscopic retrograde cholangiopancreatography: a propensity-matched analysis. Annals of gastroenterology 2025;38:446-452.
6. Dahiya DS, Chandan S, Desai A, et al. Risk of Complications After Endoscopic Retrograde Cholangiopancreatography in Pregnancy: A Propensity-Matched Analysis. Digestive diseases and sciences 2023;68:4266-4273.
7. Baydoun H, Beran A, Ramai D, et al. Advanced chronic kidney disease increases the odds of ERCP adverse events but not post-ERCP pancreatitis: a propensity-matched analysis of the US Collaborative Network. Surgical endoscopy 2026;40:404-412.
8. Kazi MAI, Khan J, Mufarrih SM, et al. Protective Impact of GLP-1 Therapy on Post-ERCP Outcomes: A TriNetX Retrospective Cohort Analysis. Journal of clinical gastroenterology 2026.
9. Hayat U, Hussain A, Ali H, et al. Post-ERCP Outcomes in Cirrhotic Patients With Thrombocytopenia: A Propensity-Matched Retrospective Comparative Analysis on TriNetX Health Research Database. JGH open : an open access journal of gastroenterology and hepatology 2026;10:e70418.
10. Chandar A, Dhaliwal L, Brar H, et al. S35 Outcomes of Endoscopic Stent vs Balloon Dilation in Primary Sclerosing Cholangitis-Related Dominant Strictures: A National Database Study. Am J Gastroenterol 2022;117:e27-e28.
11. Kilani Y, Yarra P, Castro Puello P, et al. S2165 Cannabis Use Does Not Increase the Risk of Post-Procedural Outcomes in Patients Undergoing ERCP or EUS: A Propensity Score-Matched Analysis. Am J Gastroenterol 2025;120:S466.
12. Yarra P, Coreas N, Ginnaram SR, et al. S198 Indomethacin Does Not Reduce Risk of Post-ERCP Acute Pancreatitis Compared to Other NSAIDs: A Propensity Score-Matched Analysis. Am J Gastroenterol 2025;120:S41-S42.
13. Abusuliman M, Beran A, Elfert K, et al. S2202 The Safety of Peri-ERCP Rectal Prophylactic Non-Steroidal Anti-Inflammatory Drugs (NSAIDs) in Patients With Advanced Chronic Kidney Disease (GFR <30). Am J Gastroenterol 2025;120:S473.
14. Baydoun H, Rajagopalan VR, Beran A, et al. S2207 Cirrhosis Increases the Odds of ERCP Adverse Events but Not Post-ERCP Pancreatitis: A Propensity-Matched Analysis. Am J Gastroenterol 2025;120:S474.
15. Hayat U, Afroz S, Patel P, et al. S2758 Post-ERCP Outcomes in Cirrhotic Patients With Thrombocytopenia: A Propensity-Matched Retrospective Comparative Analysis. Am J Gastroenterol 2025;120:S592.
16. Abosheaishaa H, Eldesouki M, Ibrahim A, et al. S2308 Increased Risk of ERCP-Related Complications in Patients With Decompensated Cirrhosis: A Real-World Multicenter Analysis. Am J Gastroenterol 2025;120:S496.

17. Alchirazi KA, Madi MY, El Telbany A, et al. S1623 Impact of Statin Use on Post-ERCP Complications: A U.S. Cohort Propensity-Matched Study. Am J Gastroenterol 2024;119:S1181-S1182.
18. Naseem Z, Muhammad A. S229 Impact of Obesity on In-Hospital Outcomes Following Endoscopic Retrograde Cholangiopancreatography for Acute Biliary Pancreatitis and Cholangitis. Am J Gastroenterol 2025;120:S48.
19. Aldiabat M, Madi MY, Alsakarneh S, et al. COMPLICATIONS IN PRIMARY SCLEROSING CHOLANGITIS PATIENTS UNDERGOING ERCP WITH VS WITHOUT SPHINCTEROTOMY: A PROPENSITY MATCHED ANALYSIS. Gastrointest Endosc 2025;101:S397-S398.
